# Observed-count-dependent cutoffs in PS4-LRCalc can misassign ACMG/AMP PS4 evidence strength

**DOI:** 10.64898/2026.12.01.26369372

**Authors:** Chey Loveday

## Abstract

**Background:** ACMG/AMP criterion PS4 assigns evidence from variant frequencies in affected and unaffected individuals. PS4-LRCalc extends PS4 by converting case/control carrier counts into continuous likelihood-ratio evidence weights. This interpretation requires the pathogenic-enrichment and lower-OR comparator regions to be defined before the observed carrier allocation is scored.

**Methods:** We compared the Rowlands et al. (2024) observed-noncarrier endpoint formulation with a fixed-cutoff formulation under the same carrier-conditional binomial likelihood. Conditional on fixed study margins, total carrier count, and a prespecified target odds ratio, the fixed formulation defines both integration cutoffs without the observed case-carrier allocation. We evaluated the consequence with a 2,100-cell exact finite-sum atlas and with variant-level and class-burden rows from a frozen UK Biobank whole-genome sequencing PheWAS source.

**Results:** Both implemented cutoffs depend on the observed case-carrier count. For the lower-OR comparator, the displacement from its fixed value is exactly the negative centred carrier count divided by the non-carrier total. The fixed target cutoff is the unique probability root of the expected-table odds-ratio equation; any distinct second root exceeds one. In the exact signed-tier atlas, 820 of 2,100 cells had nonzero probability of a Tavtigian tier change, with a maximum of 0.2553. Empirical tier changes depended on the target-OR selection rule, analysis level, and eligible denominator. Native-rule counts ranged from 4/598 to 127/745 at variant level and from 6/1,463 to 217/1,969 at class-burden level; paired common-support results did not preserve a single ordering across rules.

**Conclusion:** The Rowlands et al. (2024) observed-noncarrier formulation can change assigned PS4 evidence strength because the observed allocation helps define the models used to score it. The fixed-cutoff formulation preserves the likelihood and evidence scale while keeping the scored allocation out of the cutoff definitions, conditional on a prespecified target odds ratio. These are PS4 evidence-assignment events; final ACMG/AMP classification requires all evidence criteria and clinical context.

## Introduction

ACMG/AMP variant interpretation combines evidence from population frequency, case/control enrichment, segregation, functional studies, computational prediction, and other sources. Criterion PS4 addresses whether a variant is enriched in affected individuals relative to controls. The original guideline assigns strong PS4 evidence when the odds ratio is greater than 5 and its lower confidence bound exceeds 1 (Richards et al. 2015). This rule is clinically legible but converts a continuous case/control signal into one thresholded decision.

The Tavtigian framework represents ACMG/AMP evidence strengths as approximate likelihood-ratio weights (Tavtigian et al. 2018). PS4-LRCalc applies this framework to case/control carrier counts, comparing integrated likelihood support for a pathogenic-enrichment region with support for a lower-OR comparator (Rowlands et al. 2024). The intended evidence logic is direct: observed counts determine a likelihood ratio, and the likelihood ratio determines the PS4 evidence weight. The compared parameter regions must therefore retain the same meaning while the possible observed allocations are scored.

Rowlands et al. (2024) described the observed-noncarrier endpoint formulation examined here. A later related application documents a public updated-thresholds implementation (Allen et al. 2026). Accordingly, this manuscript concerns the observed-noncarrier endpoint formulation described in Rowlands et al. (2024), not the public updated-thresholds implementation documented by Allen et al. (2026). We do not reanalyse the Allen et al. data or make variant-specific clinical classifications.

In the Rowlands et al. (2024) observed-noncarrier endpoint formulation, the observed case-carrier count also enters the formulas that define both integration cutoffs. For the lower-OR comparator,

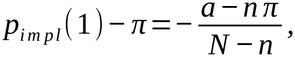

where *a* is the case-carrier count, *n*=*a*+*b*, *N* =*N*_1_ + *N*_2_, and *π* =*N*_1_ / *N*. The implemented cutoff consequently moves in the opposite direction to the centred carrier allocation. The pathogenic-enrichment cutoff has an analogous dependence. The resulting score retains the algebraic form of a likelihood ratio, but its compared regions change with the data being evaluated.

We retain the carrier-conditional binomial likelihood used by PS4-LRCalc and replace only its cutoff construction. Conditional on the study margins, total carrier count, and a prespecified target odds ratio, the fixed-cutoff formulation defines both regions without *a*. The analysis separates three questions: whether the implemented and intended regions are mathematically the same; where their scores assign different Tavtigian tiers; and how target selection and threshold proximity shape empirical relevance. Formal results support the algebra, exact finite sums support the simulation claims, and the empirical relevance and stress-test analysis supports only the evaluated case/control rows; the algebra identifies the cutoff dependence itself.

## Methods

### Likelihood-ratio score

For each analysed comparison, *a* and *b* denote case and control carrier counts, *N* _1_ and *N* _2_ denote case and control sample sizes, *n*=*a*+*b*, and *N* =*N* _1_+ *N* _2_. The original formulation uses the following carrier-conditional binomial model (Rowlands et al. 2024):

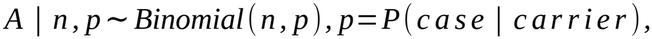

with likelihood kernel *p^a^*( 1 *− p* )*^n−a^*. The integrated score is

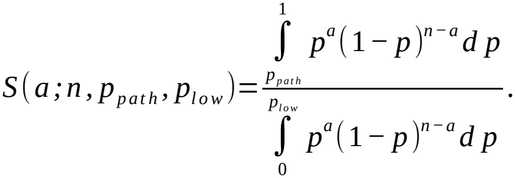

The numerator represents the pathogenic-enrichment region and the denominator the lower-OR comparator. The latter includes the neutral boundary and opposite-direction association; it is not interpreted as a clinical benignity model without additional evidence. Supplementary Methods S1 gives the complete notation and score definition.

### Implemented and fixed-cutoff formulations

Throughout the score comparison, we restrict attention to valid nondegenerate tables: *N* _1_ *, N* _2_ >0, 0<*n*<*N* =*N* _1_+ *N* _2_, 0 *≤a≤ N* _1_, and 0 *≤b≤ N* _2_.

The Rowlands et al. (2024) observed-noncarrier endpoint formulation defines

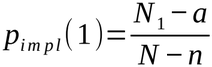

and, for target odds ratio *x* >1,

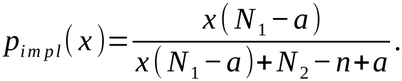

Both include *a*. The fixed lower-OR cutoff is *π* =*N* _1_ / *N*. The fixed target cutoff is the probability root of

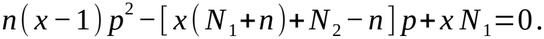

For the quadratic itself, positive study totals and *x* >0 give a root in ( 0, 1 ). Under the stated valid-table conditions and *x* >1, that root is unique in ( 0, 1 ), and every distinct second real root is greater than 1. At *x*=1, the equation reduces to *p*=*π*. Thus, conditional on fixed ( *N* _1_ *, N* _2_, *n, x* ), neither cutoff contains the observed allocation *a*, while the scored allocation still varies in the carrier-conditional likelihood. When *x* is estimated from the same row, this conditional statement isolates the cutoff construction but does not make the complete target-selection procedure prospective. An observation-dependent region requires its own prospectively specified selection and calibration rule; it does not inherit the fixed-region interpretation merely because a conditional cutoff equation is available. Supplementary Methods S2 gives the derivation.

This analysis evaluates the published integrated score as a scoring rule. It does not recast that score as a simple-hypothesis likelihood ratio or as a Bayes factor with normalized priors over its regions.

The Rowlands et al. (2024) mixed-table validation combines carrier counts expected at *p_impl_* ( *x* ) with the observed non-carrier row. Because those observed non-carrier counts also define *p_impl_* ( *x* ), the target OR is recovered by cancellation. The mixed-table validation argument is self-confirming and cannot test whether the cutoffs were defined before scoring (Supplementary Methods S3; Supplementary Figure S1).

### Exact finite-sum analysis

Evidence points were mapped to likelihood-ratio cutpoints using the exact powers from the Tavtigian evidence framework (Tavtigian et al. 2018):

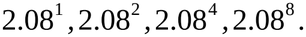

In decimal form these are 2.08, 4.3264, 18.71773696, and approximately 350.3536769, and are displayed as 2.08, 4.3, 18.7, and 350. Signed ranks from *−* 4 to +4 used inclusive evidence-point boundaries *±* 1 *, ±* 2 *, ±* 4 *, ±* 8; *LR*=1 mapped to rank zero. This signed rank is the primary tier convention. Negative signed ranks describe analytical score direction; they do not establish clinical benignity or a benign evidence criterion. A positive-evidence-only sensitivity retains a discordance only where at least one formulation assigns a positive PS4 evidence tier; it is reported separately in the supplement. All tier assignments used the exact powers and their reciprocals on the LR scale.

The primary finite-sample atlas evaluated five case/control geometries, 15 carrier totals, 14 target odds ratios, and two data-generating regimes, giving 2,100 cells. For each cell, binomial probability mass was summed over every possible case-carrier count. We recorded any implemented-versus-fixed tier change, implemented-only upgrade, implemented-only downgrade, and the median implemented/fixed LR ratio. A frozen Monte Carlo sweep was retained as a reproduction and parity layer rather than as the primary threshold result. The selected-cell pointwise Wilson intervals apply only to that Monte Carlo parity layer, not to the exact atlas probabilities. Supplementary Methods S4 gives the full design. Supplementary Figure S2 shows exact median LR geometry, Supplementary Figure S3 shows examples over the central 99.99% of binomial support, and Supplementary Figure S4 contrasts exact tier-change probabilities between the two data-generating regimes. Supplementary Table S1 lists fixed-target-generated top cells, Supplementary Table S2 lists neutral-generated top cells, and Supplementary Table S3 gives the combined exact ranking.

### Empirical target-rule sensitivity

The empirical source was a frozen panel extraction from the AstraZeneca Centre for Genomics Research PheWAS portal, dataset 6319c068-fd59-46d8-85ee-82d82482eb14, containing UK Biobank 500k whole-genome sequencing binary-trait results (Wang et al. 2021; The UK Biobank Whole-Genome Sequencing Consortium 2025; AstraZeneca Centre for Genomics Research 2026). The eligible analysis panel comprised 28 GLR-compatible genes and 49 gene-disease dyads after four prespecified incompatibility exclusions. The full-panel run full_panel_stage8 is the manuscript source.

The variant and class-burden analysis levels were evaluated separately. A unique clinical comparison in its native source table was the counting unit, and an actual Tavtigian-tier change was the primary outcome.

Seven target-OR selection rules were evaluated: the observed-row MLE, its upper and lower bounds, half and double the MLE, a dataset-derived gene/dyad anchor, and a ClinVar external anchor. The upper and lower bounds combine the endpoints of 95% marginal Clopper–Pearson carrier-proportion intervals; they are screening bounds, not a 95% odds-ratio confidence interval (Supplementary Methods S5 and S7). The observed-row MLE target rule remains part of the target-rule sensitivity analysis as a same-row stress test. It isolates cutoff construction conditional on the selected target and does not represent independent prospective specification. The dataset-derived anchor remains internal to the same source. ClinVar external-anchor target selection is non-estimable because no compatible full-panel ClinVar carrier table was available.

Native fractions use rule-specific target-validity and quality-gated denominators. Six estimable rules were also compared on common support to permit paired interpretation. Supplementary Methods S5 and Supplementary Table S4 give the definitions, target-gap measure, and full results.

### Cutoff-component, numerical, and formal validation

On the finite, unclipped evidence-point scale, the log score separates into a numerator term determined by the pathogenic-enrichment cutoff and a denominator term determined by the lower-OR cutoff. The two cutoff components are therefore independent of the order of replacement. The retained audit checks both replacement orders with zero identity failures; component comparisons use absolute unclipped magnitudes and leave non-finite rows unassigned (Supplementary Methods S6).

Controlled-target replay and four-way recomputation attributed actual tier changes to the target or comparator cutoff (Supplementary Methods S6; Supplementary Table S5). A log-space beta-tail audit checked tiers, tier-change masks, and the secondary clipped diagnostic. Raw log10 LR ratio extrema remain caveated where a censored tail makes their magnitude unstable (Supplementary Methods S7; Supplementary Table S6).

The formal validation layer proves the algebraic identities, existence and uniqueness of the admissible root, and exclusion of a distinct second root from the probability interval. Simulation frequencies, empirical mappings, numerical behaviour, and clinical interpretation remain outside its scope (Supplementary Methods S8; Supplementary Table S7; Supplementary Figure S5).

### Clinical PS4 evidence-cutoff shift grid

The clinical grid is a filtered subgroup of the native-rule sensitivity analysis. From 13,726 native-rule evaluations with 725 tier changes, restriction to the six clinical source classes retains 9,391 evaluations with 393 changes; the class filter excludes 4,335 evaluations and 332 changes. A subsequent gate requires a finite target gap and finite log scores and evidence points under both formulations and excludes no further evaluations or changes. Cell fractions are conditional on this subgroup (Supplementary Methods S9; Supplementary Table S9).

The clinical PS4 evidence-cutoff shift grid crosses three levels of the nearest log-LR distance of either score to a Tavtigian cutpoint with three target-placement bins. The distance is minimized over both fixed and implemented scores and all signed LR cutpoints; near, intermediate, and far bins use boundaries of 0.15 and 0.45 on the log10 scale. Cells report target-rule evaluations and unique comparisons. Displayed trajectories are deliberately selected, high-contrast examples; they are illustrative rather than representative and are not used to estimate rates. Supplementary Methods S9 and Supplementary Table S9 provide selection rules and complete cells. Supplementary Table S8 records analysis layers and interpretation boundaries, and Supplementary Validation Scope defines the claim limits.

## Results

### The 2024 observed-noncarrier cutoffs move with the carrier allocation being scored

Subtracting the fixed lower-OR cutoff *π* =*N* _1_ / *N* from the implemented cutoff gives

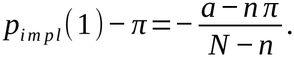

This exact identity establishes the direction and magnitude of the lower-OR cutoff displacement. Case-carrier enrichment relative to *n π* moves the implemented cutoff downward; depletion moves it upward. The target cutoff also contains *a*, with equality to its fixed counterpart only at its own expected-allocation anchor. Figure 1 shows both identities and the fixed expected-table construction.

**Table 1.**
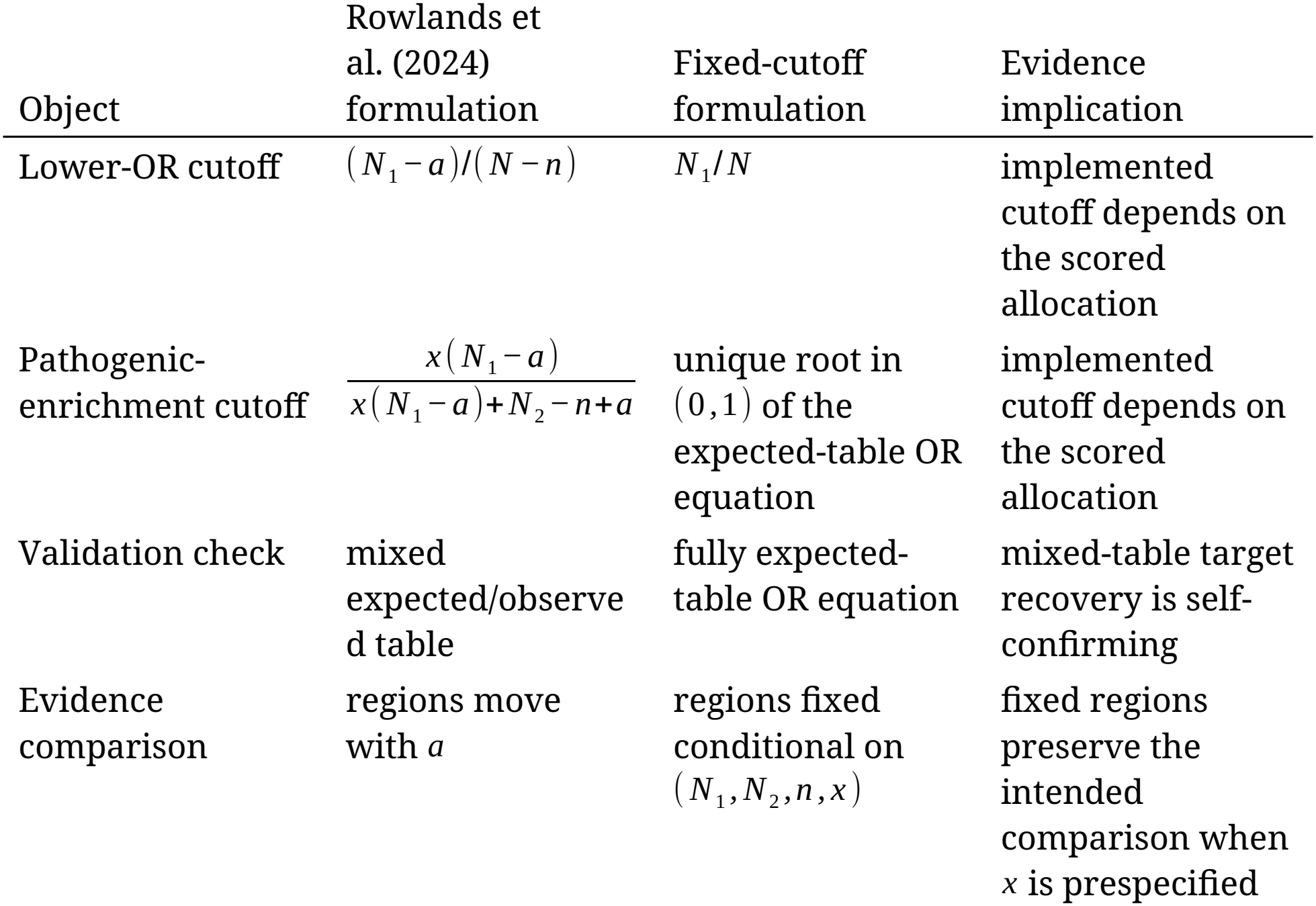
Intended versus implemented PS4 evidence models.

| Object | Rowlands et al. (2024) formulation | Fixed-cutoff formulation | Evidence implication |
|---|---|---|---|
| Lower-OR cutoff | (*N*<sub>1</sub> − *a*)/(*N* − *n*) | *N*<sub>1</sub>/*N* | implemented cutoff depends on the scored allocation |
| Pathogenic-enrichment cutoff | $\frac{x(N_1-a)}{x(N_1-a)+N_2-n+a}$ | unique root in (0,1) of the expected-table OR equation | implemented cutoff depends on the scored allocation |
| Validation check | mixed expected/observed table | fully expected-table OR equation | mixed-table target recovery is self-confirming |
| Evidence comparison | regions move with *a* | regions fixed conditional on (*N*<sub>1</sub>, *N*<sub>2</sub>, *n*, *x*) | fixed regions preserve the intended comparison when *x* is prespecified |

**Figure 1.**
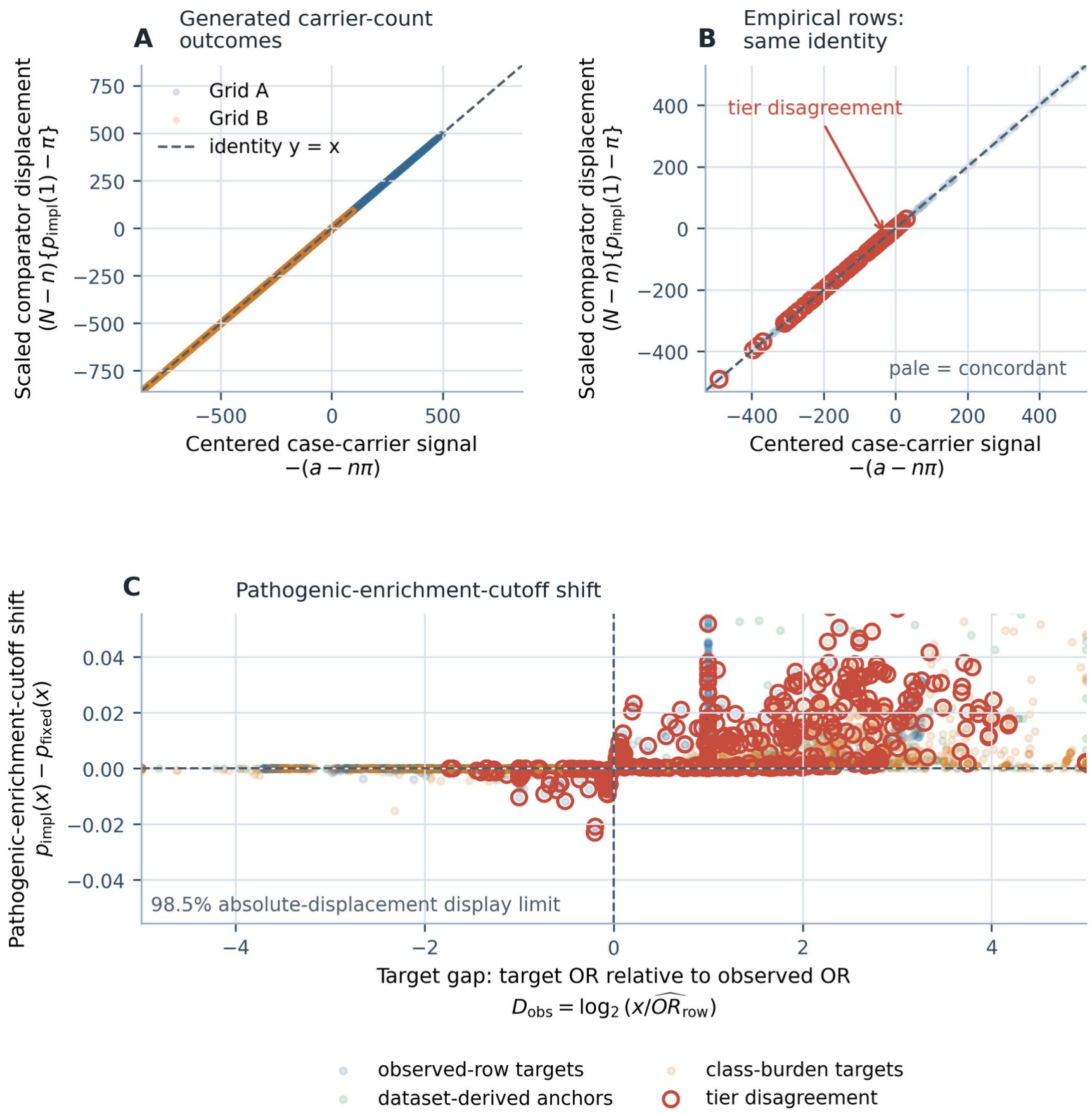
Observed-count-dependent shift in PS4 evidence cutoffs. Panel A shows the deterministic relationship between the observed case-carrier count and the implemented lower-OR comparator cutoff; the grey dashed line marks the algebraic identity. Panel B overlays empirical rows on the same geometry; large open markers indicate rows where the implemented and fixed-cutoff formulations assign different PS4 evidence strengths. Panel C shows the pathogenic-enrichment cutoff shift against target OR placement relative to the observed row. Blue denotes observed-row targets, orange denotes class-burden targets, green denotes dataset-derived anchors, and red open rings identify tier disagreement. Panel C limits its display range at the 98.5th percentile; all source rows remain in the archived figure dataset. Figure source data are listed in the repository manifest.

### Exact finite sums locate tier changes near evidence cutpoints

The implemented and fixed-cutoff formulations assigned the same tier throughout 1,280 of 2,100 atlas cells. The remaining 820 cells had nonzero tier-change probability on the signed rank scale. Of all atlas cells, 247 had a tier-change probability of at least 5% and 116 at least 10%. Implemented-only upgrades occurred with nonzero probability in 496 cells, downgrades in 592, and both directions in 268. The positive-evidence-only sensitivity retained 700 cells with nonzero disagreement probability; it excludes changes wholly among negative tiers.

Under fixed target-cutoff data generation, the maximum any-direction tier-change probability was 0.236263 at *N*_1_=1,000, *N*_2_=9,000, *n*=800, and *x*=1.075; the median implemented/fixed LR ratio was 1.06885. Under neutral-cutoff data generation, the maximum was 0.255308 at *N*_1_=1,000, *N*_2_=9,000, *n*=1,000, and *x*=1.2, with median ratio 0.67326. The largest upgrade probability remained 0.218665, whereas the largest downgrade probability was 0.225648. Figure 2 displays upward tier disagreement in the balanced and 1:4 cohorts; the 0.255308 maximum above concerns any-direction disagreement in the neutral-generated 1:9 cohort; Supplementary Tables S1-S3 report any-direction, upgrade, and downgrade probabilities.

**Figure 2.**
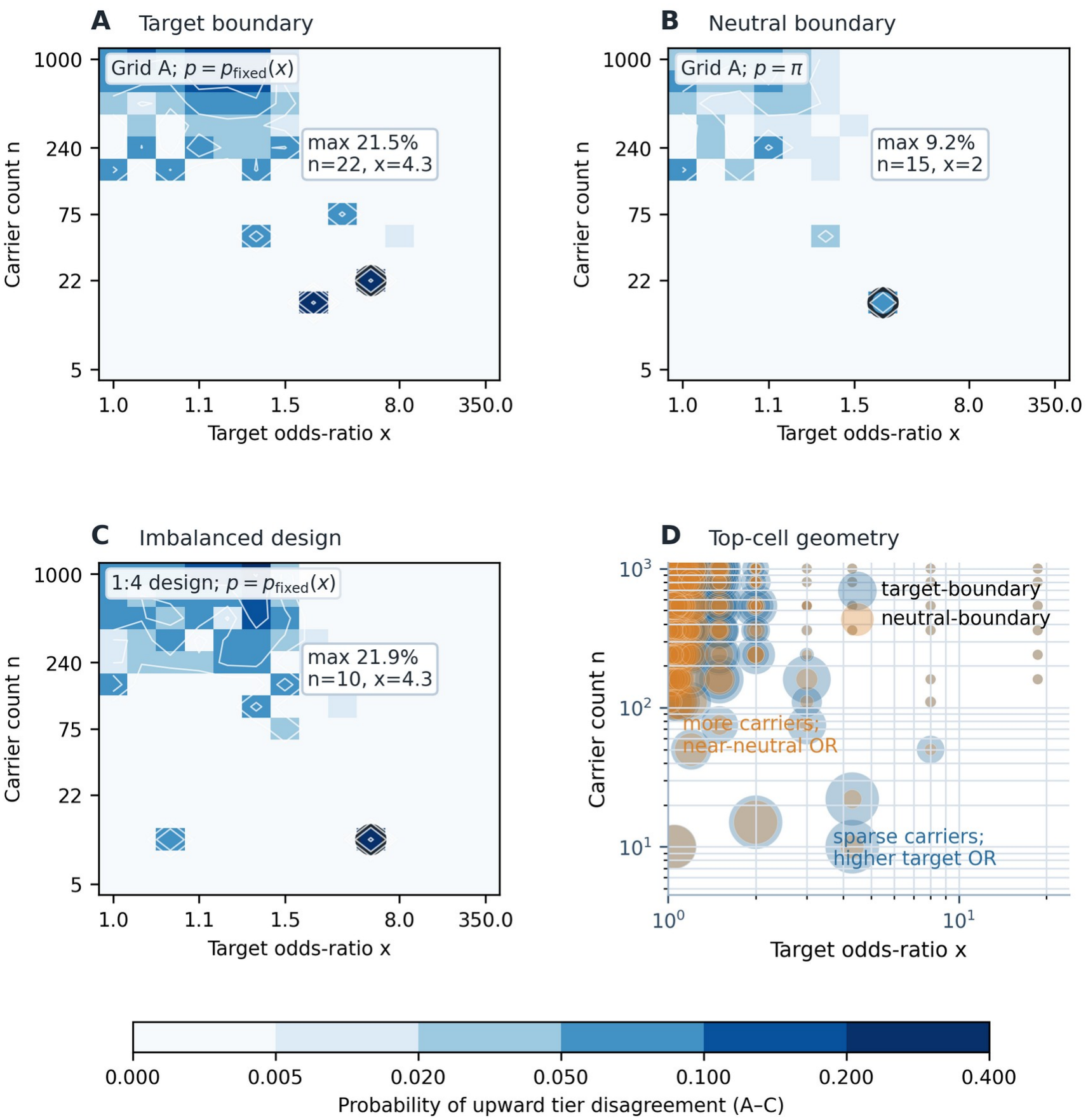
Finite-sample conditions where cutoff shifts change PS4 evidence strength. Panels A and B map implemented-only upward tier-disagreement probabilities across carrier-count and target-OR regimes for fixed target-cutoff and neutral-cutoff data generation in the balanced design. Panel C repeats the fixed-target-generated upward-disagreement geometry under a 1:4 design. Panel D overlays the 350 highest nonzero upward-disagreement cells per data-generating regime, with ranked any-direction, upgrade, and downgrade probabilities reserved for Supplementary Tables S1-S3. The 0.255308 any-direction maximum reported in the text is from neutral-cutoff data generation in the 1:9 cohort; these panels summarize upward disagreement in the stated cohorts. Colour encodes upward-disagreement probability, solid white contours mark probability levels, and point overlays identify top-cell regimes. Figure source data are listed in the repository manifest.

### Empirical sensitivity depends on target selection, analysis level, and support

Table 2 reports actual tier changes in the full-panel run. On native eligible denominators, the upper-bound observed-row rule produced 127/745 variant-level changes (17.0%) and 217/1,969 class-burden changes (11.0%). The observed-row MLE produced 102/736 (13.9%) and 24/1,934 (1.2%), respectively. The dataset-derived gene/dyad anchor produced 4/598 (0.67%) at variant level and 37/1,279 (2.9%) at class-burden level.

**Table 2.**
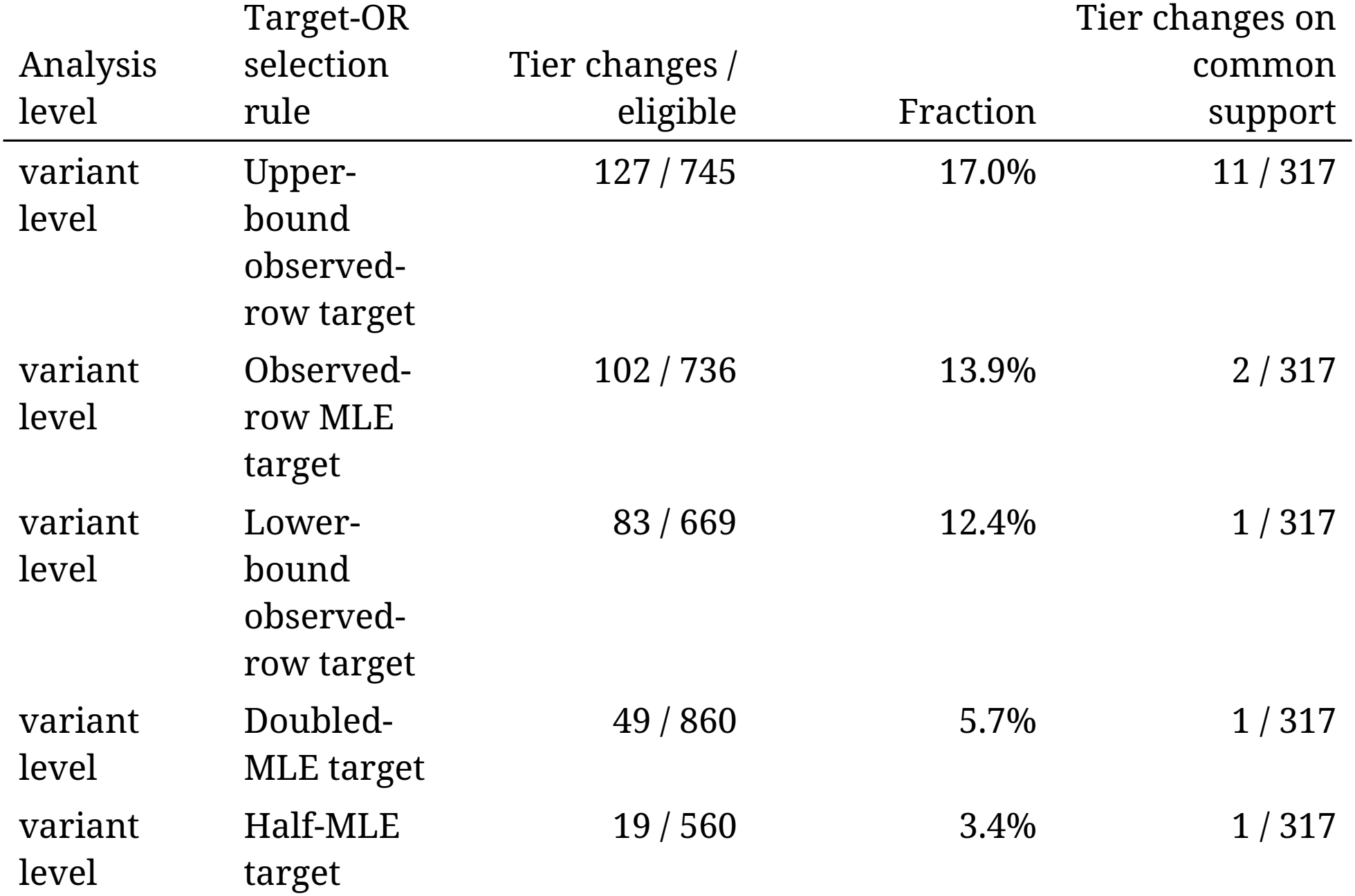
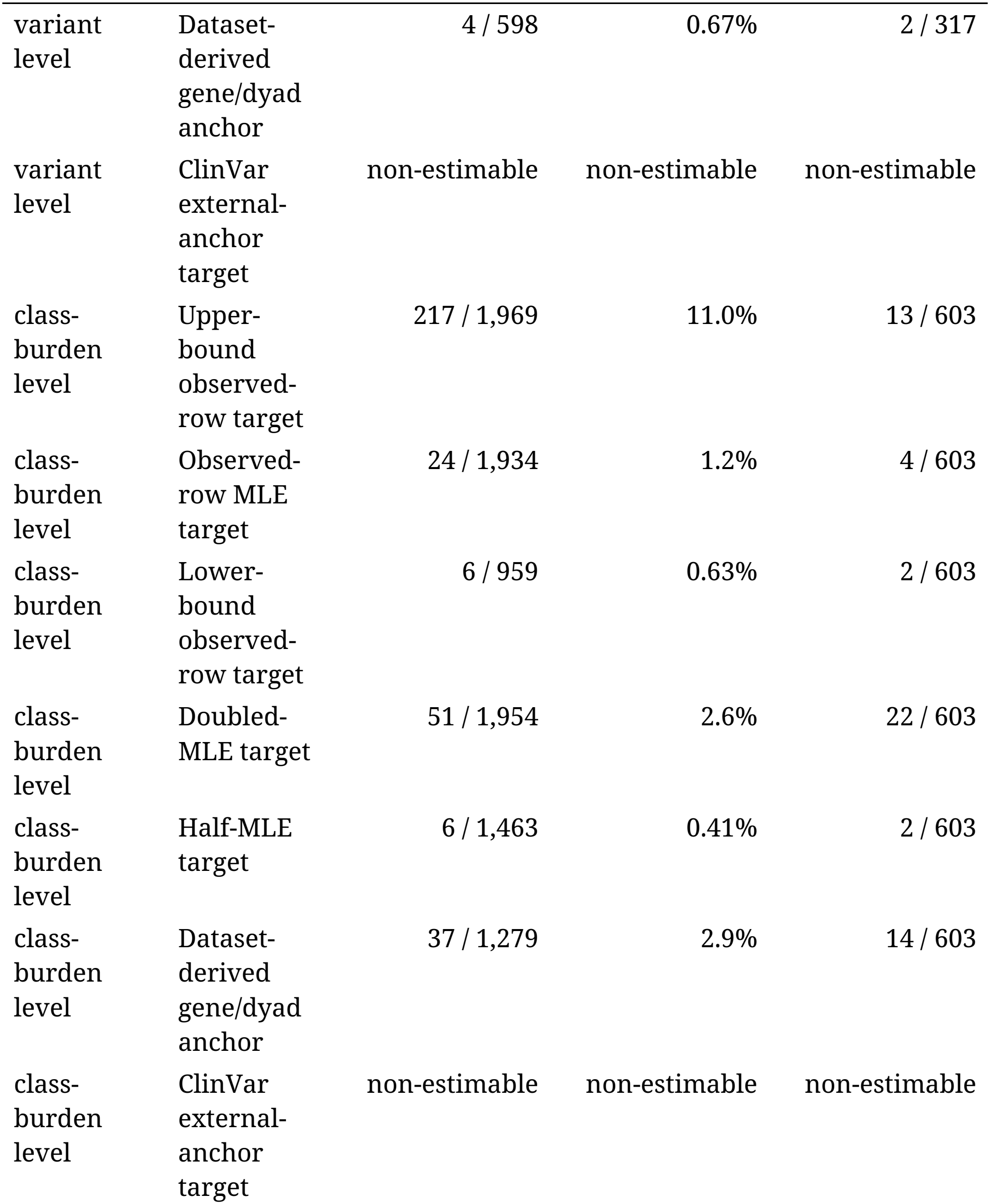
PS4 evidence-strength disagreement by target OR selection rule.

These percentages cannot be read as a simple ranking because target validity changes the eligible rows. On common support, the variant-level upper-bound rule had 11 changes among 317 comparisons, while the other estimable rules each had one or two. At class-burden level, the doubled-MLE rule had 22 changes among 603 comparisons, followed by the dataset-derived anchor with 14 and the upper-bound rule with 13. Figure 3 locates these events by target gap and distance from a cutpoint.

**Figure 3.**
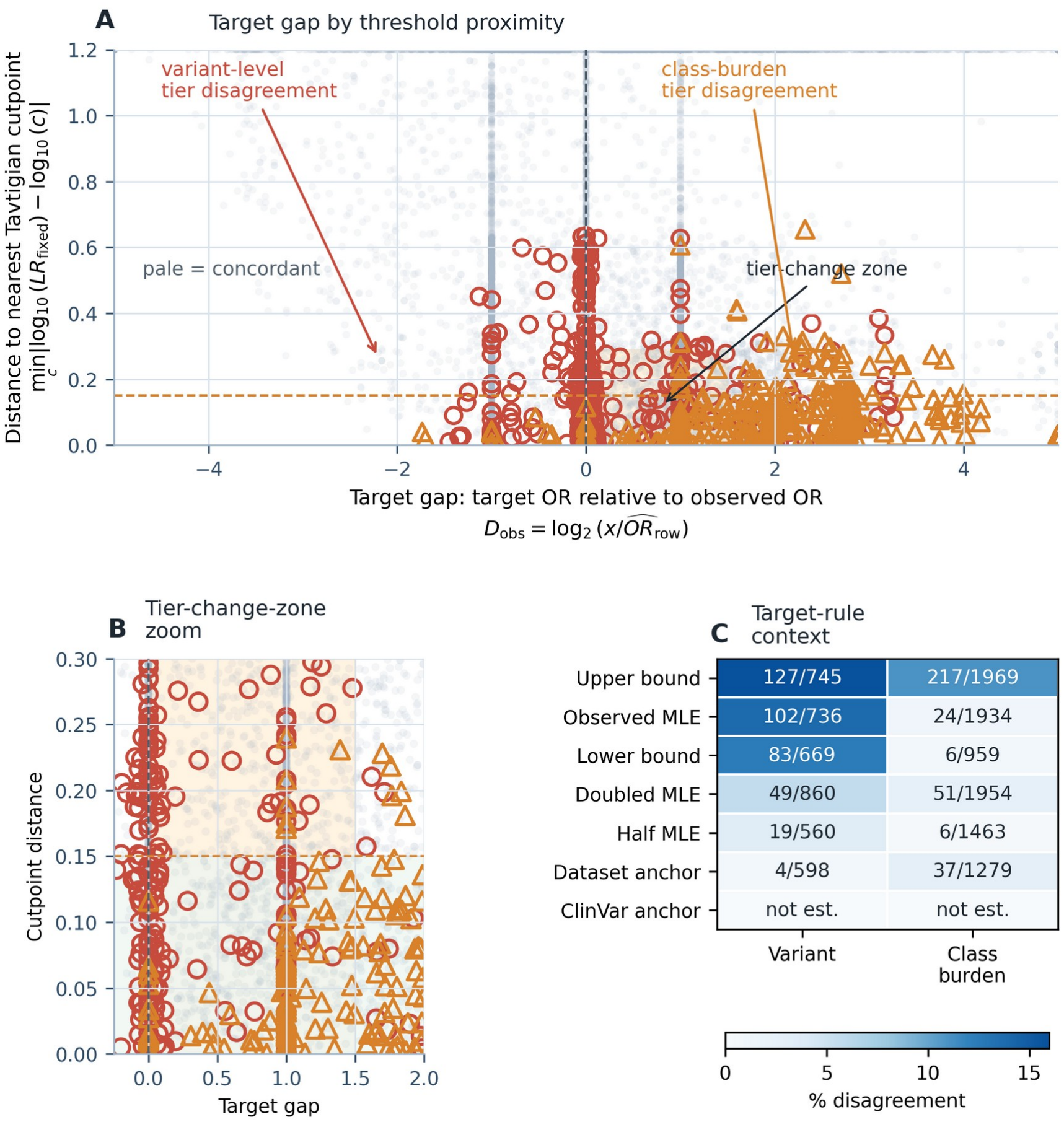
PS4 evidence disagreement by target OR placement and Tavtigian cutpoint proximity. Panel A plots target OR relative to observed OR (D_obs = log2(target OR / observed-row OR)) against distance to the nearest signed Tavtigian cutpoint (min | log10(LR_fixed) - log10(c)|, where c includes the four exact pathogenic-side powers and their reciprocals). Background points are eligible rows with the same assigned PS4 evidence strength under both formulations; open foreground markers are disagreement rows. Displayed target gaps are clipped at *±* 5 and displayed cutpoint distances at 1.2; the archived source retains unclipped values. Panel B zooms the neighbourhood where modest positive target gap and cutpoint proximity coincide. Panel C gives denominator context as a compact tile matrix and is not a substitute for the exact values in Table 2. Figure source data are listed in the repository manifest.

### Cutoff-component attribution changes with the target rule

Controlled-target replay covered 49,023 evaluations across four source tables and found no stored-value mismatch. At both analysis levels, the lower-OR comparator component was larger in every tier-changing comparison for the observed-row MLE, lower-bound and half-MLE rules: respectively 102, 83 and 19 variant-level changes, and 24, 6 and 6 class-burden changes. Variant-level upper-bound changes were mixed: 69 pathogenic-enrichment and 58 lower-OR-comparator components. The doubled-MLE and dataset-derived anchor splits were 48 versus 1 and 4 versus 0 at variant level, and 51 versus 0 and 32 versus 5 at class-burden level. Class-burden upper-bound changes split 216 versus 1 (Table 3; Figure 4).

**Table 3.**
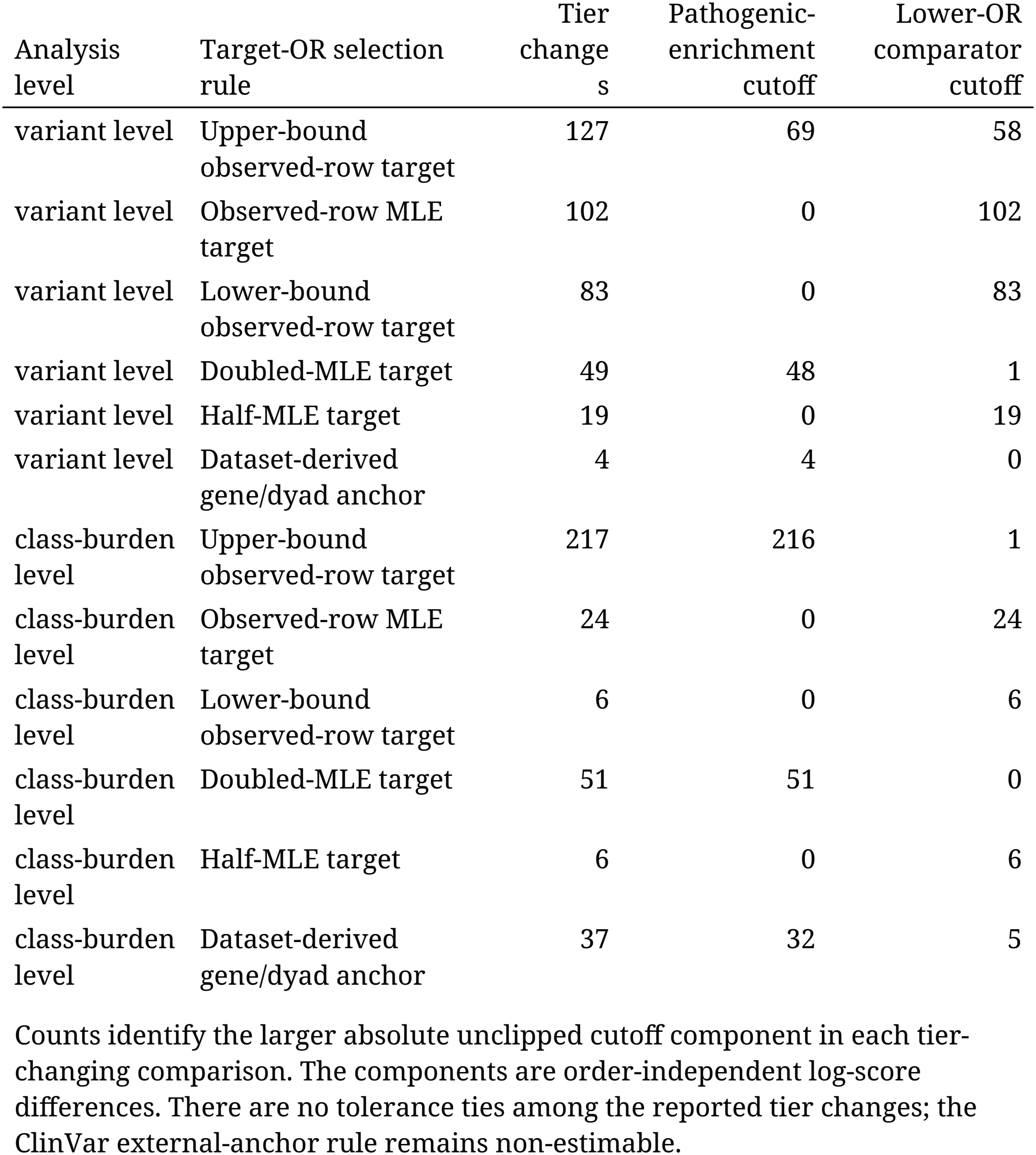
Lower-OR-comparator versus pathogenic-enrichment cutoff drivers of disagreement.

| Analysis level | Target-OR selection rule | Tier changes | Pathogenic-enrichment cutoff | Lower-OR comparator cutoff |
|---|---|---|---|---|
| variant level | Upper-bound observed-row target | 127 | 69 | 58 |
| variant level | Observed-row MLE target | 102 | 0 | 102 |
| variant level | Lower-bound observed-row target | 83 | 0 | 83 |
| variant level | Doubled-MLE target | 49 | 48 | 1 |
| variant level | Half-MLE target | 19 | 0 | 19 |
| variant level | Dataset-derived gene/dyad anchor | 4 | 4 | 0 |
| class-burden level | Upper-bound observed-row target | 217 | 216 | 1 |
| class-burden level | Observed-row MLE target | 24 | 0 | 24 |
| class-burden level | Lower-bound observed-row target | 6 | 0 | 6 |
| class-burden level | Doubled-MLE target | 51 | 51 | 0 |
| class-burden level | Half-MLE target | 6 | 0 | 6 |
| class-burden level | Dataset-derived gene/dyad anchor | 37 | 32 | 5 |

Counts identify the larger absolute unclipped cutoff component in each tier-changing comparison. The components are order-independent log-score differences. There are no tolerance ties among the reported tier changes; the ClinVar external-anchor rule remains non-estimable.

**Figure 4.**
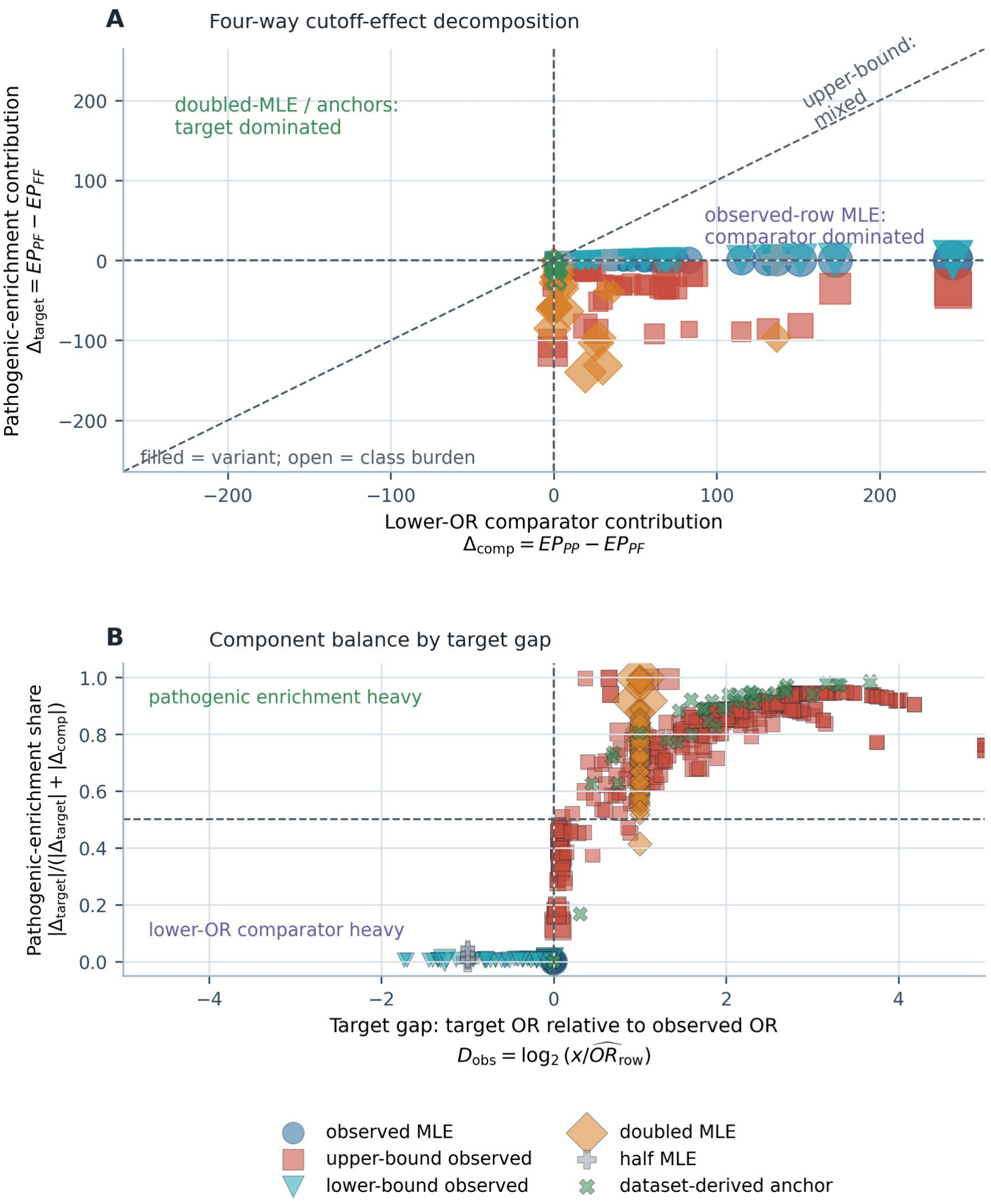
Lower-OR-comparator versus pathogenic-enrichment cutoff drivers of PS4 evidence disagreement. Panel A separates lower-OR-comparator-cutoff, mixed, and pathogenic-enrichment-cutoff drivers of disagreement by plotting the two cutoff-effect components on a shared phase plane. Marker shape identifies the target OR selection rule; filled markers are variant-level comparisons and open markers are class-burden comparisons, providing redundancy in greyscale. Grey dashed reference lines mark equal signed components and zero-component positions; attribution compares absolute unclipped component magnitudes (Table 3; Supplementary Methods S6). Panel B plots component balance against target OR placement relative to the observed row, showing how target-rule choice changes the mechanism among disagreement rows. Figure source data are listed in the repository manifest.

The log-space numerical audit covered 2,954 records. It identified 786 records with a single-tail underflow or censored fold magnitude, but no Tavtigian tier or tier-change mismatch and no secondary clipped-diagnostic mismatch. Raw log10 LR ratio extrema remain caveated; the primary tier assignments were stable in the audited records.

### Threshold proximity determines whether a cutoff shift changes PS4 evidence strength

Figure 5 places empirical score movement on one shared LR scale. Across its nine cells, evaluation totals range from 414 to 3,170 and tier-change counts from 1 to 161. Near-cutpoint cells contain both overcalls and undercalls where the target lies just above the observed OR; in far-from-cutpoint cells, most cutoff-induced LR shifts leave assigned PS4 evidence strength unchanged. These are summaries of target-rule evaluations, not prevalence estimates.

**Figure 5.**
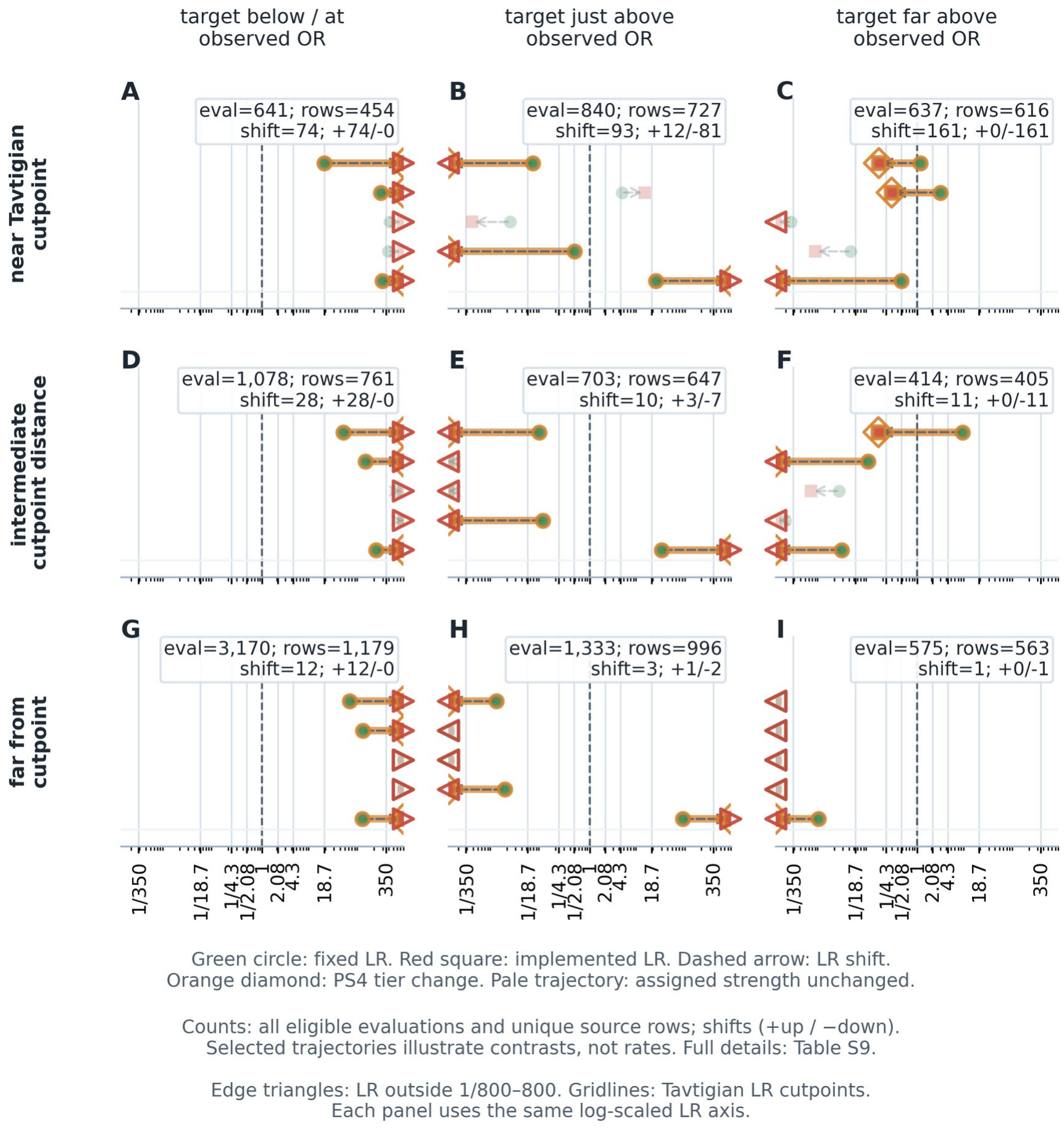
Clinical PS4 evidence-cutoff shift grid on a shared LR scale. The grid includes 9,391 evaluations with 393 tier changes. Relative to Table 2, the clinical-class filter removes 4,335 evaluations and 332 changes; the subsequent finite-score/target-gap gate removes none (Supplementary Methods S9; Supplementary Table S9). Cell fractions apply to this subgroup. Row assignment uses the smaller distance of either fixed or implemented log10 LR to the nearest signed Tavtigian cutpoint: near is at most 0.15, intermediate is above 0.15 and at most 0.45, and far is above 0.45. The 3 *×* 3 grid crosses threshold proximity (near Tavtigian cutpoint, intermediate distance, far from cutpoint) with target placement relative to observed enrichment (target below or at observed OR, target just above observed OR, target far above observed OR). Column assignment uses the numeric target gap D_obs = log2(target OR / observed-row OR) for every target rule, including dataset-derived anchors; Supplementary Methods S9 specifies the selection. Each cell displays selected high-contrast LR trajectories on the same log-LR scale: green points are fixed-cutoff LR values, red points are implemented LR values, grey dashed arrows show the score shift, orange open diamonds identify threshold-crossing PS4 evidence overcall or undercall trajectories, and faint grey trajectories mark shifts that leave assigned evidence strength unchanged. Overcall and undercall refer to signed-score tiers; changes wholly within nonpositive tiers do not imply gain or loss of positive PS4 evidence strength. LR values outside the displayed range from 1/800 to 800 are shown at the corresponding edge with left- or right-pointing censor triangles; archived values remain uncensored. Cell annotations summarize all eligible rows in the cell; displayed trajectories are illustrative rather than representative and are not used to estimate rates. Changes involving positive tiers concern PS4 evidence assignment; final ACMG/AMP classification requires all evidence criteria and clinical context. Figure source data are listed in the repository manifest; full cell summaries and displayed rows are in Supplementary Table S9.

The grid makes the threshold mechanism visible without treating selected trajectories as representative. Displayed examples show implemented movement relative to the fixed score; the cell annotations and Supplementary Table S9 carry the complete denominators.

#### Box 1.

**Clinical interpretation scope**

PS4 can become a load-bearing evidence element when other evidence is limited. Figure 5 demonstrates PS4 evidence overcall relative to the fixed-cutoff reference, PS4 undercall, and cutoff shifts that leave assigned evidence strength unchanged. These deliberately selected, high-contrast examples are illustrative rather than representative and are not used to estimate rates.

The labels describe signed-score tier changes relative to the fixed-cutoff score. A change wholly within nonpositive tiers does not imply gain or loss of positive PS4 evidence strength. These are not final variant classifications or estimates of clinical harm. Final ACMG/AMP classification requires all evidence criteria and clinical context, including disease mechanism, inheritance, phenotype fit, segregation, functional evidence, and expert review.

## Discussion

The Rowlands et al. (2024) observed-noncarrier endpoint formulation is intended to assign PS4 evidence strength by comparing observed case/control carrier counts across prespecified pathogenic-enrichment and lower-OR comparator regions; it allows those same observed counts to help define the cutoffs used in that comparison. The lower-OR comparator cutoff dependence has a closed-form identity, and the pathogenic-enrichment-cutoff dependence follows from the published formula. Their clinical relevance is determined by whether the resulting score movement crosses an evidence-strength cutpoint.

The fixed-cutoff repair is deliberately narrow. It retains the carrier-conditional binomial likelihood, integrated score, target OR, and Tavtigian mapping. Conditional on fixed study margins, carrier total, and target OR, it changes only the cutoff definitions. The observed allocation then enters the likelihood but not the compared regions. This distinction is especially important for same-row target rules: holding a row-derived *x* fixed between methods gives a valid controlled stress test of cutoff construction, while the target-selection procedure itself remains data-derived.

The exact atlas explains why modest median LR ratios can coexist with appreciable tier-change probabilities. A discrete tier changes whenever sufficient probability mass lies on opposite sides of a cutpoint under the two scores. The atlas consequently reports both directions and uses exact binomial sums at exact computational thresholds. Its result is a finite statement about the declared geometries, carrier totals, target values, and data-generating regimes.

The empirical analysis adds relevance rather than a population incidence estimate. Native-rule fractions answer how often a tier change occurred among rows eligible for that rule. Common support asks a different, paired question and changes the apparent ordering. The divergence between those summaries is informative: target selection alters both the score and the set of comparisons for which scoring is valid. The dataset-derived anchor also remains an internal sensitivity construction, whereas the genuinely external ClinVar target could not be estimated from the available full-panel data.

Figure 5 translates these findings onto the signed-score tier scale. Near a cutpoint, a cutoff shift can change the tier; farther away, even visibly large LR movement may remain within one tier. The selected trajectories demonstrate mechanisms, while the full cell summaries provide the denominators. Changes involving positive tiers concern criterion-level PS4 evidence assignment; wholly nonpositive changes do not imply gain or loss of positive PS4 evidence strength. Neither establishes an unobserved final variant classification.

The practical requirement is direct: continuous PS4 implementations should state the compared parameter regions, define their cutoffs independently of the allocation being scored, and disclose how the target OR was selected. A prespecified external target provides the clearest fixed-cutoff interpretation. Same-row targets can still serve transparent sensitivity analyses, provided their conditional role is stated.

## Limitations

The mathematical result is conditional on the carrier-conditional binomial likelihood and the target-region interpretation used by the Rowlands et al. (2024) observed-noncarrier endpoint formulation. The fixed-cutoff construction is a repair within that framework; it does not establish that every target-OR selection rule is clinically appropriate.

The exact atlas is finite and covers declared geometries rather than every possible study design. The empirical full-panel analysis uses frozen AZ PheWAS summary rows and prespecified quality, phenotype, and target-validity filters. Native denominators differ among target rules, and common-support analysis reduces the evaluated set. Dataset-derived anchors are not independent external evidence, and ClinVar external anchoring was non-estimable.

The analysis measures criterion-level PS4 tier changes, not final ACMG/AMP classification changes, patient outcomes, or population harm. The log-space audit validates tier stability for the evaluated records while leaving extreme log10 LR ratio magnitudes censored where individual beta tails underflow.

## Conclusions

Continuous PS4 likelihood-ratio scoring requires the pathogenic-enrichment and lower-OR regions to retain fixed meanings while an observed carrier allocation is evaluated. In the Rowlands et al. (2024) observed-noncarrier endpoint formulation, both cutoffs depend on that allocation.

A fixed-cutoff formulation restores the intended comparison under the same likelihood by defining the cutoffs without the scored allocation, conditional on fixed margins, carrier total, and target OR. Exact finite-sum and empirical analyses show that the practical consequence is selective: it depends on threshold proximity, target selection, analysis level, and eligibility support.

## Supporting information

Appednix - Formal Assurance

## Data Availability

Empirical case/control summary statistics were obtained from the AstraZeneca Centre for Genomics Research PheWAS dataset 6319c068-fd59-46d8-85ee-82d82482eb14. Data access and reuse are subject to the AZ PheWAS Data License Agreement v1.2. Simulation inputs and permitted derived outputs will be made available in the GitHub companion repository at v1.0.0 once this preprint is posted. Source AZ PheWAS rows and individual-level UK Biobank data are not redistributed.

https://public.cgr.astrazeneca.com/BULK-DOWNLOAD/V01/

https://azphewas.com/phenotypeView/6319c068-fd59-46d8-85ee-82d82482eb14/MjAwMDEjMTAwMiNicmVhc3QgY2FuY2Vy/vlr

## Funding

This work was self-funded by the author. Neither the author nor Overdog.AI LTD received external grants, payments, services, or in-kind support for any aspect of this work.

## Competing interests

Chey Loveday contributed to the initial development of the methodology described by Rowlands et al. (2024) and is a coauthor of Allen et al. (2026), which credits contributions to derivation, boundary updating, and Lean4 verification. The author reports no financial competing interests.

## Ethics and consent

This methodological study used simulations and secondary analysis of already openly available aggregate case/control summary statistics from the AZ PheWAS portal under its stated data-use terms. It involved no new participant recruitment, intervention, contact, or collection of identifiable participant information, and no individual-level UK Biobank data were accessed or included. No new participant consent was obtained for this secondary aggregate-data analysis. The work did not involve new human-participant research; no study-specific ethics approval or exemption is claimed.

## Trial registration

Not applicable. This study did not prospectively assign people or groups to a health-related clinical or educational intervention.

## Author contributions

Chey Loveday: Conceptualization, Methodology, Software, Formal analysis, Investigation, Data curation, Visualization, Writing—original draft, Writing— review and editing, and Project administration.

## Acknowledgements

AstraZeneca UK Ltd is acknowledged as the producer of the AZ PheWAS results.

## Clinical use statement

This preprint evaluates a method for assigning PS4 evidence strength. It does not provide variant-specific clinical classifications and is not a substitute for disease-specific ACMG/AMP specifications or expert clinical interpretation.

## Data and code availability

### Data availability

Simulation inputs and complete permitted derived outputs underlying the analyses are included in the release repository. Empirical case/control summary statistics were obtained from AstraZeneca Centre for Genomics Research PheWAS dataset 6319c068-fd59-46d8-85ee-82d82482eb14. The AZ CGR bulk-data landing page provides the source access route; access and reuse are subject to the AZ PheWAS Data License Agreement version 1.2, including Research Use Only restrictions and CC BY 4.0 terms for non-restricted uses. No newly generated or source individual-level participant data are released.

### Code availability

The release repository is private during final author review and medRxiv screening and will be made public immediately after the initial preprint is visibly posted. Repository commit: the exact reviewed commit will be tagged privately as v1.0.0 before deposit at CheyLoveday/ps4-lrcalc-endpoint-public; the corresponding GitHub release, titled “medRxiv v1”, will be published without changing that tag after posting. Archive DOI: assigned after archival deposit and added to the versioned record. License: code is MIT; manuscript text and original figures are CC BY 4.0. The repository contains analysis code, frozen input manifests, exact-atlas and permitted summary audit outputs, manuscript sources, generated tables, figure sources, and Pandoc exports. Restricted-data caveat: source AZ PheWAS rows and individual-level UK Biobank data are not redistributed; access to the aggregate source is through the cited AZ portal and its agreement.

## Declaration of generative AI and AI-assisted technologies in the manuscript preparation process

OpenAI Codex and ChatGPT were used to assist with manuscript drafting, organization, figure-contract checks, and repository-based consistency checks. The author reviewed and edited AI-assisted content and takes responsibility for the content of this manuscript.

## Preprint versioning and journal submission disclosure

Preprint status: preprint, not peer reviewed. Preprint version/date: v1, prepared 18 September 2026. Supplement version: v1, paired with this manuscript version. Preprint DOI: assigned by medRxiv on posting. Preprint license: CC BY 4.0. Published article link: to be added following journal publication. Journal submission disclosure: any subsequent journal submission will disclose the preprint record and link it to the published article when available.

## Notes

### Author Declarations

We used simulations and secondary analysis of openly available aggregate case/control summary statistics from the AstraZeneca Centre for Genomics Research UK Biobank whole-genome sequencing PheWAS (dataset 6319c068-fd59-46d8-85ee-82d82482eb14). The summary tables were exported directly from the AZ PheWAS website (https://azphewas.com/). The corresponding source release is listed at https://public.cgr.astrazeneca.com/BULK-DOWNLOAD/V01/ and is subject to the AZ PheWAS Data License Agreement v1.2. The study used aggregate summary statistics, with no access to individual-level UK Biobank data and no new participant recruitment or intervention.

