## Supplementary material for "Observed-count-dependent cutoffs in PS4-LRCalc can misassign ACMG/AMP PS4 evidence strength": Appednix - Formal Assurance

#### Scope and conclusion

### PS4-LR endpoint analysis

##### Formal-assurance report v1 | 18 October 2026

This additive report documents formal validation of the registered mathematical layer of the PS4-LR endpoint analysis. Lean is a validation layer, not the source of scientific derivation. The target is the observed-noncarrier endpoint construction, not PS4 or likelihood-ratio reasoning in general.

The release assurance profile was MET at F6 under the separately recorded Mac-execution Amendment A1 and optional-checker Amendment A2. This is a scoped evidence decision: 51 named theorems and 20 named definitions in 15 registry groups. Supporting lemmas, adapters and definitions are not 71 independent scientific claims.

This P1 report reuses identity-checked F5 execution and F6 correspondence-review evidence. P1 does not re-execute the kernels, rerun the empirical workflow or change any theorem, locked statement, paper number, main manuscript or supplement. The historical appendix is preserved byte-for-byte; its earlier human-only and outstanding-checker labels remain historical rather than being rewritten.

Excluded: universal Python/JSON/binary64 or SciPy correctness; integrated-score calibration, confidence coverage, clinical interpretation or clinical validity; empirical provenance qualification; whole-paper verification; and hostile-code isolation. Restricted clinical rows and private development history are not publication inputs.

Prepared by the main Codex repository agent for author review. The F6 semantic review was a separate read-only activity by the construction agent, not independent mathematical review. A12 is NOT_RUN. Neither F6 nor this report supplies independent human review, author approval or publication authority.

The checked standalone publication-source snapshot is still private. P2 document/release qualification, P3 author approval and release locking, and P4 posting/public visibility remain separate gates. This PDF is a reviewable P1 deliverable, not a submitted or published paper.

### Assumptions, gates and claim boundaries

The fixed-margin endpoint results use exact rational or real arithmetic and the hypotheses of each displayed statement. The core admissible branch has positive margins and study count, positive noncarrier count, target OR threshold $x > 1$ and an endpoint in the open interval $(0, 1)$. Weaker algebraic statements retain their actual weaker hypotheses; field division is totalized and denominator hypotheses must not be dropped when interpreting ratios.

The neutral boundary is OR = 1, distinct from the lower-OR comparator OR <= 1. The pathogenic-enrichment region has OR >= x with $x > 1$. Algebraic recovery at an anchor does not establish prospective, data-independent target selection when $x$ itself is estimated from the scored row.

F6 assessed A01 scope/snapshot, A02 frozen specification, A03 semantic review, A04 proof mapping, A05 build/lint, A06 transitive axioms, A07 boundary analysis, A08 native replay, A09 frozen comparison, A10 external checking, A11 clean reproduction and A13 reporting as PASS. These are the release-profile requirements. A12 independent mathematical review remains NOT_RUN; a critical profile is not claimed.

The original F3 all-checker policy outcome remains F3_NOT_MET. A2 records a new policy assessment rather than relabelling that execution: required native/exporter/Comparator/Nanoda checks, coverage, axioms, provenance and clean reproduction remain mandatory; lean4lean is optional. A mathematical discrepancy in any checker would still block the affected claim. None was observed in the retained optional-checker compatibility failure.

The historical F5 aggregate still says INCOMPLETE because its then-pending A03 review had not run. F6 completed that review and assessed the unchanged executable inputs. This report cites both historical and final outcomes without retroactively modifying either receipt.

Targeted controls cover candidate positions inside and outside brackets, endpoints and singleton brackets; beta parameters equal to one, asymmetric shapes, $p = 0$ and $p = 1$, $a = 0$, $a = n$ and $n = a = 0$; and a deliberately wrong n-versus-n+1 comparison. Finite controls detect encoding errors; they do not prove universal implementation conformance.

### A11.5 - candidate-error enclosure

Claim. If the exact rational bracket checker accepts $(lo, hi)$, it supplies a unique real root $q$ in $[lo, hi]$, in the admissible open unit interval, with the target expected-table OR. For any exact rational candidate $c$, define $E(c,lo,hi) = max(|c-lo|, |c-hi|)$. Then $|c-q| <= E$. There is no assumption that $c$ lies in the bracket.

Step 1 - obtain the root. Apply rootBracketCheck_sound to the acceptance hypothesis. Retain its witness $q$, enclosure, root equation, open-interval uniqueness and expected-table OR conclusion. Acceptance includes the model/sign and strict unit-interval conditions; a rejected bracket has no such conclusion.

Step 2 - prove the real endpoint lemma. Given $lo <= q <= hi$, split on $c <= q$. In this case $|c-q| = q-c <= hi-c <= |hi-c| = |c-hi|$. In the other case $q <= c$ and $|c-q| = c-q <= c-lo <= |c-lo|$. In either case the chosen endpoint distance is at most their maximum. This includes equality at endpoints and $lo = hi$.

Step 3 - transfer the exact bound. The order-preserving rational-to-real cast respects subtraction, absolute value and maximum. Apply abs_sub_le_max_endpoint to the retained $q$ and rewrite the endpoint maximum as the cast of candidateErrorBound. Reuse the same $q$; do not replace or weaken the other certificate conclusions.

Formal mapping: CandidateError.lean defines candidateErrorBound, proves abs_sub_le_max_endpoint and proves rootBracketCheck_candidate_error_sound. The exact frozen statements follow in the statement appendix. This adds two theorems and one definition, not a new numerical solver.

A finite binary64 candidate can be represented by its exact rational value, after which the theorem applies to that value. This is not a proof that a Python float-to-rational conversion, JSON parser, root search, tolerance rule or every numerical branch is correct. Certificate search remains an untrusted producer; exact certificate checking and finite implementation fixtures are distinct assurance layers.

### B2 - derivative and finite telescope

Claim. For natural alpha >= 1 and beta >= 1, let M = alpha+beta-1 and H(p) be the inclusive binomial count-tail sum from alpha to M. The incomplete beta B(p) is the genuine interval integral from 0 to p of t^(alpha-1)(1-t)^(beta-1), not a finite sum defined to equal H.

Step 1 - a polynomial representation. Let b(m,k)(p) = choose(m,k) p^k (1-p)^(m-k) denote the Bernstein polynomial on its natural index range. H is the sum of b(M,k) for k = alpha,...,M. Positivity of the shapes ensures M >= 1 and alpha-1 <= M-1, so the required natural subtractions are justified.

Step 2 - differentiate. The pinned Mathlib Bernstein derivative identity yields b'(M,k) = M [b(M-1,k-1) - b(M-1,k)] for the positive k used here. betaBernstein_derivative instantiates the library identity at k-1. A terminal zero polynomial is discarded using its out-of-degree index; no negative exponent is introduced.

Step 3 - telescope. beta_sum_difference cancels the interior terms over the inclusive finite interval. Hence H'(p) = M b(M-1,alpha-1)(p) = K p^(alpha-1)(1-p)^(beta-1), where K = M choose(M-1,alpha-1) = M! / [(alpha-1)!(beta-1)!]. betaDerivativeScale_pos proves K > 0 from the positive integer hypotheses.

Step 4 - identify endpoints. betaTailPolynomial_zero proves H(0)=0 and betaTailPolynomial_one proves H(1)=1. Natural powers have the usual 0^0=1 convention; the polynomial endpoints therefore include alpha=1, beta=1 and alpha=beta=1 without an unproved limiting argument.

Formal mapping: betaTailPolynomial_derivative and betaTail_hasDerivAt connect the polynomial telescope to the real derivative; betaTailPolynomial_eval connects it to betaBinomialUpperTail. These are reviewable supporting lemmas, not additional statistical claims.

### B2 - integration, complement and posterior shift

Step 5 - integrate. The kernel is a continuous real polynomial. The fundamental theorem of calculus, $H(0)=0$ and the derivative identity give $H(p) = K B(p)$. betaTail_integral proves this identity. At $p=1$, $H(1)=1$ gives $B(1)=1/K>0$, establishing incompleteBeta_one_pos. Division by the nonzero normalizer proves I_p(alpha,beta) = B(p)/B(1) = H(p).

Step 6 - take the complement. The full degree-M Bernstein sum is one. Split its index set into the disjoint inclusive ranges 0,...,alpha-1 and alpha,...,M. betaBinomial_tails_sum and one_sub_regularizedIncompleteBeta_eq_lowerTail therefore give 1-I_p as the lower count tail, with no omitted or doubled boundary term.

Step 7 - substitute the scoring shapes. Under a <= n, set alpha=a+1 and beta=n-a+1. Arithmetic yields M=n+1 and alpha-1=a. Thus I_p is the count tail a+1,...,n+1, and 1-I_p is 0,...,a, both for binomial size n+1. posterior_regularizedIncompleteBeta_tails records their conjunction. The sampling model in B1 has size n; it must not be substituted for this n+1 identity.

Boundary and scope review. The statement includes p=0 and p=1, a=0, a=n and n=a=0. Helpers establish the polynomial/FTC relation for all real p, but the locked main tail statements retain 0 <= p <= 1 unchanged. Shapes are positive integers, not arbitrary positive real numbers or values accepted by a numerical near-integer tolerance.

Formal mapping: BetaBinomial.lean contains eight named definitions and fifteen theorems: the four frozen theorems plus eleven support lemmas. The six frozen beta definitions, candidate bound and all four frozen supporting theorem signatures (one root-enclosure and three beta) are reproduced in the appendices with all registry-designated principal statements. The two remaining polynomial helper definitions are also included.

This identity does not show score calibration, neutral-boundary validity, confidence coverage or clinical validity. It does not verify SciPy, underflow policy, logarithmic summation or floating-point branch selection. Those remain separate implementation and empirical questions.

### Checker results and qualification

Native Lean / Comparator - PASS in both F5 clean passes. All 51 registered theorem statements, required dependencies and used-axiom guards were compared against the separately frozen challenge; native replay used env.replay'. All 20 named definitions were present in the checked export. The challenge was built independently from proof-erased trusted source, with no solution imports; placeholders in that challenge do not authorize axioms in the solution.

Nanoda (Rust) - PASS for typechecking the same solution NDJSON export in each clean pass: 37,202 declarations checked with no typechecker errors. A retained optional pretty-printer diagnostic says 'Unable to print axioms' (one pretty-printer error). This is not suppressed or represented as a diagnostic-free run. Separate transitive axiom auditing and Comparator's used-axiom guard were mandatory; the Nanoda configuration's unpermitted_axiom_hard_error was false, unsafe_permit_all_axioms was false, and the nat/string extensions were enabled.

lean4lean - OPTIONAL_COMPATIBILITY_NOT_MET under A2, not PASS. The upstream pinned checker encountered recursion compatibility limits. A separately recorded checker-only fuel change from 10,000 to 100,000 built successfully, but the fresh defaultInit attempt terminated with exit 134 and 'Stack overflow detected. Aborting.' No full-project lean4lean check ran. No mathematical proof discrepancy was observed; compatibility failure is not proof rejection. No further checker engineering is claimed.

F5 repeated all 28 required qualification fixture outcomes, then used two distinct initially empty project directories. Each pass checked all 51 theorems, the 20 definitions, and the exact same solution/challenge export hashes; each also passed 670 focused tests with no failures, errors, skips or deselections, certificate/boundary fixtures and frozen-input integrity. Qualification separately ran 405 focused tests.

The F5 execution ran locally on arm64 macOS 27.0.1 (Darwin 27.0.0), 18 October 2026, 20:14:14-20:31:37 UTC. No Linux, cloud, VM or container was used. No project compiled objects were shared between clean passes. The exact pinned dependency cache was shared and hash-checked unchanged: this is clean project reproduction with a documented dependency cache, not a cache-free rebuild of every library.

### Trust boundaries and axiom interpretation

All 51 theorem closures used exactly {propext, Classical.choice, Quot.sound}; the complete per-theorem inventory follows. These are the accepted standard Lean/Mathlib foundations: propositional extensionality, classical choice and quotient soundness. No sorryAx, project axiom or native assertion is admitted. Definitions have bodies rather than theorem-axiom verdicts; their coverage is recorded separately.

Comparator is not an independent mathematical derivation: it compares the configured statement/definition dependencies and replays with Lean's native kernel. Nanoda adds a distinct Rust checking implementation, but shares the exported representation, source specification and selected dependency inputs. Frontend/exporter errors, incorrect specification-to-paper correspondence, common dependency assumptions, hardware/runtime failures and accepted foundations remain trust boundaries. Multiple checks are not multiplied into numerical confidence probabilities.

The Mac Seatbelt adapter denied network access and constrained writes to .lake and /dev for the trusted-source checking workflow. Host reads and general execution were allowed. This is neither a claim of Linux Landlock equivalence nor a complete hostile-code sandbox. The scope is trusted project/challenge source, not adversarial plugin qualification.

F5 retained resource bounds of 900 seconds per project command, 600 seconds for tool builds, sampled process-tree RSS at most 12 GiB, exports at most 2 GiB, scratch/project at most 6 GiB and at least 1 GiB free disk reserve. Resource controls and byte hashes identify the observed execution; they do not establish mathematical soundness.

Semantic review remains indispensable. F6 reviewed the 71 entries and 15 groups against the frozen scientific account, including domains, casts, positivity, denominator hypotheses, natural subtraction, interval endpoints and posterior $n+1$ indexing; no blocking semantic mismatch was found. RootProperties.lean has narrative wording mentioning $[0,1]$, but its actual theorem uses Ioo(0,1). This report follows the exact open-interval statement and does not widen it.

A12 independent mathematical review remains NOT_RUN. The main construction agent's correspondence review, the kernels and this page review are different activities, none of which substitutes for independent human review or author acceptance.

### Implementation correspondence and exclusions

Fixed endpoint implementation. The maintained fixed_boundary.py uses an exact x==1.0 branch, a stable paired-root formula and scaled 64-epsilon discriminant/endpoint repairs and clipping. Its accepted nonnegative numerical domain is broader than the strict formal branch. The algebraic theorems do not prove IEEE-754 rounding, every numerical tolerance or this whole Python function correct.

Frozen sweep producer. The retained producer uses np.isclose, a direct quadratic formula and closed-unit filtering. It is a distinct historical implementation, not silently replaced by the maintained stable-root routine. No sweep was rerun or promoted for F1-P1; theorem-backed and empirical claims remain distinct.

Beta tails. The maintained wrapper uses SciPy when resolved, recognizes near-integer shapes with tolerance 1e-10 and has a finite inclusive log-sum fallback. Its beta 'upper' complement corresponds to the lower COUNT tail; the formal betaBinomialUpperTail represents I_p and therefore the upper COUNT tail. These naming directions must not be conflated.

Numerical exceptional values. Zero tails may have log value -infinity, and unresolved 0/0 may yield NaN; infinity and unresolved-result policies have finite regression checks, not universal formal proofs. Arbitrary real shapes, near-integer recognition, numerical library accuracy and logarithmic underflow/overflow remain excluded from B2.

Exact certificates. Lean proves soundness of the exact rational rootBracketCheck. Finite fixtures compare relevant certificate encodings and expected boundaries. They do not prove universal Python JSON parsing or binary64-to-rational conformance. The root-search producer is untrusted and may fail to find a certificate without contradicting certificate soundness.

Finite probability algebra. binomialMass_nonneg and binomialMass_sum establish the stated finite count-mass facts, not an end-to-end measure-space/event model, calibrated integrated LR, neutral-boundary validity, confidence coverage or clinical interpretation. The report does not convert evidence-tier discordance or empirical relevance overlays into theorem conclusions.

Detailed correspondence sources: formal/implementation_map.md, formal/f1_candidate_error.md, formal/f2_beta_binomial.md and the F6 correspondence-review.md. The report is additive; all original paper documents, figures, numerical inputs and historical appendix remain frozen.

### Exact principal statements

Namespace: CarfProofs.Projects.PS4LR. Verbatim registered signatures; no proof bodies. Hypotheses and totalized-field conventions govern interpretation.

#### PS4LR-ANCHOR-001 / anchor_iff

```
theorem anchor_iff (x N₁ N₂ n a q : ℝ)
    (hx : 0 < x)
    (hn : 0 < n)
    (hcar : 0 < N₁ + N₂ − n)
    (hq_mem : q ∈ Set.Ioo (0 : ℝ) 1)
    (hroot : Q n x N₁ N₂ q = 0)
    (hden : x * (N₁ − a) + N₂ − n + a ≠ 0) :
    p_plug_xR x N₁ N₂ n a = q ↔ a = n * q
```

#### PS4LR-TAIL-001 / regularizedIncompleteBeta_eq_upperTail

```
theorem regularizedIncompleteBeta_eq_upperTail
    (α β : ℕ)
    (hα : 1 ≤ α)
    (hβ : 1 ≤ β)
    (p : ℝ)
    (hp0 : 0 ≤ p)
    (hp1 : p ≤ 1) :
    regularizedIncompleteBeta α β p = betaBinomialUpperTail α β p
```

#### PS4LR-ROOT-ERROR-001 / rootBracketCheck_candidate_error_sound

```
theorem rootBracketCheck_candidate_error_sound
    (n x N₁ N₂ c lo hi : ℚ)
    (accepted : rootBracketCheck n x N₁ N₂ lo hi = true) :
    ∃ q ∈ Set.Icc (lo : ℝ) (hi : ℝ),
      Q (n : ℝ) (x : ℝ) (N₁ : ℝ) (N₂ : ℝ) q = 0 ∧
      (∀ p ∈ Set.Ioo (0 : ℝ) 1,
        Q (n : ℝ) (x : ℝ) (N₁ : ℝ) (N₂ : ℝ) p = 0 → p = q) ∧
      ORR ((n : ℝ) * q) ((n : ℝ) * (1 − q))
        ((N₁ : ℝ) − (n : ℝ) * q)
        ((N₂ : ℝ) − (n : ℝ) + (n : ℝ) * q) = (x : ℝ) ∧
      |(c : ℝ) − q| ≤ (candidateErrorBound c lo hi : ℝ)
```

#### PS4LR-MONOTONICITY-001 / p_plug_x_strict_antitone

```
theorem p_plug_x_strict_antitone
    (x N₁ N₂ n a₁ a₂ : Rat)
    (hx : 0 < x)
    (hNn : 0 < N₁ + N₂ − n)
    (ha : a₁ < a₂)
    (hden₁ : 0 < x * (N₁ − a₁) + N₂ − n + a₁)
    (hden₂ : 0 < x * (N₁ − a₂) + N₂ − n + a₂) :
    p_plug_x x N₁ N₂ n a₂ < p_plug_x x N₁ N₂ n a₁
```

### Exact principal statements

Namespace: CarfProofs.Projects.PS4LR. Verbatim registered signatures; no proof bodies. Hypotheses and totalized-field conventions govern interpretation.

#### PS4LR-PROBABILITY-001 / binomialMass_sum

```
theorem binomialMass_sum (n : ℕ) (p : ℝ) :
    (∑ k ∈ Finset.range (n + 1), binomialMass n p k) = 1
```

#### PS4LR-QUADRATIC-001 / fixed_boundary_quadratic

```
theorem fixed_boundary_quadratic
    (x N₁ N₂ n p : Rat)
    (hn : n ≠ 0)
    (hp : 1 - p ≠ 0)
    (hc : N₁ - n * p ≠ 0) :
    OR
        (n * p)
        (n * (1 - p))
        (N₁ - n * p)
        (N₂ - n + n * p) = x ↔
      n * (x - 1) * p ^ 2 - (x * (N₁ + n) + N₂ - n) * p + x * N₁ = 0
```

#### PS4LR-CELLS-001 / root_expected_table_or

```
theorem root_expected_table_or (n x N₁ N₂ p : ℝ)
    (hx : 0 < x)
    (hn : 0 < n)
    (hcar : 0 < N₁ + N₂ - n)
    (hp_mem : p ∈ Set.Ioo (0 : ℝ) 1)
    (hroot : Q n x N₁ N₂ p = 0) :
    ORR (n * p) (n * (1 - p)) (N₁ - n * p) (N₂ - n + n * p) = x
```

#### PS4LR-MIXED-001 / mixed_table_or_eq_x

```
theorem mixed_table_or_eq_x
    (x n c d : Rat)
    (hn : n ≠ 0)
    (hc : c ≠ 0)
    (hd : d ≠ 0)
    (hden : x * c + d ≠ 0) :
    OR
        (n * (x * c / (x * c + d)))
        (n * (d / (x * c + d)))
        c
        d = x
```

### Exact principal statements

Namespace: CarfProofs.Projects.PS4LR. Verbatim registered signatures; no proof bodies. Hypotheses and totalized-field conventions govern interpretation.

#### PS4LR-DISPLACEMENT-001 / plug_minus_pi_identity

```
theorem plug_minus_pi_identity
    (N₁ a N n : Rat) (hN : N ≠ 0) (hNn : N - n ≠ 0) :
    p_plug N₁ a N n - π N₁ N = -(a - n * π N₁ N) / (N - n)
```

#### PS4LR-NULL-001 / expected_null_or_one

```
theorem expected_null_or_one
    (N₁ N₂ n : Rat)
    (hN : N₁ + N₂ ≠ 0)
    (hn : n ≠ 0)
    (hN₁ : N₁ ≠ 0)
    (hN₂ : N₂ ≠ 0)
    (hNn : N₁ + N₂ - n ≠ 0) :
    OR
        (n * (N₁ / (N₁ + N₂)))
        (n * (1 - N₁ / (N₁ + N₂)))
        (N₁ - n * (N₁ / (N₁ + N₂)))
        (N₂ - n * (1 - N₁ / (N₁ + N₂))) = 1
```

#### PS4LR-ROOT-CERT-001 / rootBracketCheck_sound

```
theorem rootBracketCheck_sound (n x N₁ N₂ lo hi : ℚ)
    (accepted : rootBracketCheck n x N₁ N₂ lo hi = true) :
    ∃ q ∈ Set.Icc (lo : ℝ) (hi : ℝ),
      Q (n : ℝ) (x : ℝ) (N₁ : ℝ) (N₂ : ℝ) q = 0 ∧
      (∀ p ∈ Set.Ioo (0 : ℝ) 1,
        Q (n : ℝ) (x : ℝ) (N₁ : ℝ) (N₂ : ℝ) p = 0 → p = q) ∧
      ORR ((n : ℝ) * q) ((n : ℝ) * (1 - q))
        ((N₁ : ℝ) - (n : ℝ) * q) ((N₂ : ℝ) - (n : ℝ) + (n : ℝ) * q) = (x : ℝ)
```

#### PS4LR-ROOT-EXISTS-001 / root_exists_in_unit_interval

```
theorem root_exists_in_unit_interval (n x N₁ N₂ : ℝ)
    (hx : 0 < x) (hN₁ : 0 < N₁) (hN₂ : 0 < N₂) :
    ∃ p ∈ Set.Ioo 0 1, Q n x N₁ N₂ p = 0
```

#### PS4LR-ROOT-UNIQUE-001 / root_unique_in_unit_interval

```
theorem root_unique_in_unit_interval (n x N₁ N₂ : ℝ)
    (hx : 1 < x) (hn : 0 < n) (_hN₁ : 0 < N₁) (hN₂ : 0 < N₂)
    (p₁ p₂ : ℝ)
    (hp₁_mem : p₁ ∈ Set.Ioo 0 1) (hp₂_mem : p₂ ∈ Set.Ioo 0 1)
    (hp₁_root : Q n x N₁ N₂ p₁ = 0) (hp₂_root : Q n x N₁ N₂ p₂ = 0) :
    p₁ = p₂
```

### Exact principal statements

Namespace: CarfProofs.Projects.PS4LR. Verbatim registered signatures; no proof bodies. Hypotheses and totalized-field conventions govern interpretation.

#### PS4LR-ROOT-ORDER-001 / root_other_gt_one

```
theorem root_other_gt_one (n x N₁ N₂ : ℝ)
    (hx : 1 < x) (hn : 0 < n) (hN₁ : 0 < N₁) (hN₂ : 0 < N₂)
    (p₁ p₂ : ℝ)
    (hp₁_mem : p₁ ∈ Set.Ioo 0 1)
    (hp₁_root : Q n x N₁ N₂ p₁ = 0)
    (hp₂_root : Q n x N₁ N₂ p₂ = 0)
    (hne : p₁ ≠ p₂) :
    1 < p₂
```

### Exact frozen supporting statements

Namespace: CarfProofs.Projects.PS4LR. Verbatim registered signatures; no proof bodies. Hypotheses and totalized-field conventions govern interpretation.

#### Frozen specification / abs_sub_le_max_endpoint

```
theorem abs_sub_le_max_endpoint
    {c lo q hi : ℝ}
    (hloq : lo ≤ q)
    (hqhi : q ≤ hi) :
    |c - q| ≤ max |c - lo| |c - hi|
```

#### Frozen specification / incompleteBeta_one_pos

```
theorem incompleteBeta_one_pos
    (α β : ℕ)
    (hα : 1 ≤ α)
    (hβ : 1 ≤ β) :
    0 < incompleteBeta α β 1
```

#### Frozen specification / one_sub_regularizedIncompleteBeta_eq_lowerTail

```
theorem one_sub_regularizedIncompleteBeta_eq_lowerTail
    (α β : ℕ)
    (hα : 1 ≤ α)
    (hβ : 1 ≤ β)
    (p : ℝ)
    (hp0 : 0 ≤ p)
    (hp1 : p ≤ 1) :
    1 - regularizedIncompleteBeta α β p = betaBinomialLowerTail α β p
```

#### Frozen specification / posterior_regularizedIncompleteBeta_tails

```
theorem posterior_regularizedIncompleteBeta_tails
    (a n : ℕ)
    (ha : a ≤ n)
    (p : ℝ)
    (hp0 : 0 ≤ p)
    (hp1 : p ≤ 1) :
    regularizedIncompleteBeta (a + 1) (n - a + 1) p =
      ∑ k ∈ Finset.Icc (a + 1) (n + 1),
        (Nat.choose (n + 1) k : ℝ) * p ^ k * (1 - p) ^ (n + 1 - k) ∧
    1 - regularizedIncompleteBeta (a + 1) (n - a + 1) p =
      ∑ k ∈ Finset.Icc 0 a,
        (Nat.choose (n + 1) k : ℝ) * p ^ k * (1 - p) ^ (n + 1 - k)
```

### Exact registered definitions

Namespace: CarfProofs.Projects.PS4LR. Verbatim registered signatures; no proof bodies. Hypotheses and totalized-field conventions govern interpretation.

#### PS4LR-DEFINITIONS-001 / p_plug_xR

```
noncomputable def p_plug_xR (x N₁ N₂ n a : ℝ) : ℝ :=
  x * (N₁ - a) / (x * (N₁ - a) + N₂ - n + a)
```

#### PS4LR-TAIL-001 / betaKernel

```
noncomputable def betaKernel (α β : ℕ) (t : ℝ) : ℝ :=
  t ^ (α - 1) * (1 - t) ^ (β - 1)
```

#### PS4LR-TAIL-001 / incompleteBeta

```
noncomputable def incompleteBeta (α β : ℕ) (p : ℝ) : ℝ :=
  ∫ t in (0 : ℝ)..p, betaKernel α β t
```

#### PS4LR-TAIL-001 / regularizedIncompleteBeta

```
noncomputable def regularizedIncompleteBeta (α β : ℕ) (p : ℝ) : ℝ :=
  incompleteBeta α β p / incompleteBeta α β 1
```

#### PS4LR-TAIL-001 / betaBinomialSize

```
def betaBinomialSize (α β : ℕ) : ℕ :=
  α + β - 1
```

#### PS4LR-TAIL-001 / betaBinomialUpperTail

```
def betaBinomialUpperTail (α β : ℕ) (p : ℝ) : ℝ :=
  ∑ k ∈ Finset.Icc α (betaBinomialSize α β),
    (Nat.choose (betaBinomialSize α β) k : ℝ) * p ^ k *
      (1 - p) ^ (betaBinomialSize α β - k)
```

#### PS4LR-TAIL-001 / betaBinomialLowerTail

```
def betaBinomialLowerTail (α β : ℕ) (p : ℝ) : ℝ :=
  ∑ k ∈ Finset.Icc 0 (α - 1),
    (Nat.choose (betaBinomialSize α β) k : ℝ) * p ^ k *
      (1 - p) ^ (betaBinomialSize α β - k)
```

#### PS4LR-TAIL-001 / betaTailPolynomial

```
noncomputable def betaTailPolynomial (n a : ℕ) : Polynomial ℝ :=
  ∑ k ∈ Finset.Icc a n, bernsteinPolynomial ℝ n k
```

### Exact registered definitions

Namespace: CarfProofs.Projects.PS4LR. Verbatim registered signatures; no proof bodies. Hypotheses and totalized-field conventions govern interpretation.

#### PS4LR-TAIL-001 / betaDerivativeScale

```
noncomputable def betaDerivativeScale (α β : ℕ) : ℝ :=
  (betaBinomialSize α β : ℝ) * (Nat.choose (betaBinomialSize α β - 1) (α - 1) : ℝ)
```

#### PS4LR-ROOT-ERROR-001 / candidateErrorBound

```
def candidateErrorBound (c lo hi : ℚ) : ℚ :=
  max |c - lo| |c - hi|
```

#### PS4LR-DEFINITIONS-001 / π

```
def π (N₁ N : Rat) : Rat := N₁ / N
```

#### PS4LR-DEFINITIONS-001 / p_plug

```
def p_plug (N₁ a N n : Rat) : Rat := (N₁ - a) / (N - n)
```

#### PS4LR-DEFINITIONS-001 / p_plug_x

```
def p_plug_x (x N₁ N₂ n a : Rat) : Rat :=
  x * (N₁ - a) / (x * (N₁ - a) + N₂ - n + a)
```

#### PS4LR-DEFINITIONS-001 / OR

```
def OR (a b c d : Rat) : Rat := (a * d) / (b * c)
```

#### PS4LR-DEFINITIONS-001 / binomialMass

```
def binomialMass (n : ℕ) (p : ℝ) (k : ℕ) : ℝ :=
  p ^ k * (1 - p) ^ (n - k) * (n.choose k : ℝ)
```

#### PS4LR-DEFINITIONS-001 / ORR

```
noncomputable def ORR (a b c d : ℝ) : ℝ := (a * d) / (b * c)
```

#### PS4LR-DEFINITIONS-001 / QR

```
def QR (n x N₁ N₂ p : ℚ) : ℚ :=
  n * (x - 1) * p ^ 2 - (x * (N₁ + n) + N₂ - n) * p + x * N₁
```

### Exact registered definitions

Namespace: CarfProofs.Projects.PS4LR. Verbatim registered signatures; no proof bodies. Hypotheses and totalized-field conventions govern interpretation.

#### PS4LR-DEFINITIONS-001 / rootBracketCondition

```
def rootBracketCondition (n x N₁ N₂ lo hi : ℚ) : Prop :=
  1 < x ∧ 0 < n ∧ 0 < N₁ ∧ 0 < N₂ ∧ 0 < N₁ + N₂ - n ∧
  0 < lo ∧ lo ≤ hi ∧ hi < 1 ∧ 0 ≤ QR n x N₁ N₂ lo ∧ QR n x N₁ N₂ hi ≤ 0
```

#### PS4LR-DEFINITIONS-001 / rootBracketCheck

```
def rootBracketCheck (n x N₁ N₂ lo hi : ℚ) : Bool :=
  decide (rootBracketCondition n x N₁ N₂ lo hi)
```

#### PS4LR-DEFINITIONS-001 / Q

```
noncomputable def Q (n x N₁ N₂ p : ℝ) : ℝ :=
  n * (x - 1) * p ^ 2 - (x * (N₁ + n) + N₂ - n) * p + x * N₁
```

### Registry and per-theorem axiom inventory

All names below have prefix CarfProofs.Projects.PS4LR. A = exactly {propext, Classical.choice, Quot.sound} for each theorem. A dash marks a definition (checked export, not a theorem axiom verdict). P = principal; S = supporting lemma; C = scientific corollary; F = field adapter; D = definition.

| Declaration | Group | Role | Axioms |
| --- | --- | --- | --- |
| anchor_iff | ANCHOR | P | A |
| anchor_recovery | ANCHOR | S | A |
| anchor_uniqueness | ANCHOR | S | A |
| displacement_from_anchor | ANCHOR | C | A |
| p_plug_xR_cast | ANCHOR | F | A |
| p_plug_xR_difference_identity | ANCHOR | S | A |
| OR_cast | CELLS | F | A |
| Q_eq_cell_form | CELLS | S | A |
| fixed_boundary_quadratic_real | CELLS | S | A |
| root_cells_pos | CELLS | C | A |
| root_expected_table_or | CELLS | P | A |
| OR | DEFINITIONS | D | - |
| ORR | DEFINITIONS | D | - |
| Q | DEFINITIONS | D | - |
| QR | DEFINITIONS | D | - |
| binomialMass | DEFINITIONS | D | - |
| p_plug | DEFINITIONS | D | - |
| p_plug_x | DEFINITIONS | D | - |
| p_plug_xR | DEFINITIONS | D | - |
| rootBracketCheck | DEFINITIONS | D | - |
| rootBracketCondition | DEFINITIONS | D | - |
| π | DEFINITIONS | D | - |
| plug_minus_pi_identity | DISPLACEMENT | P | A |
| mixed_table_or_eq_x | MIXED | P | A |

### Registry and per-theorem axiom inventory

All names below have prefix CarfProofs.Projects.PS4LR. A = exactly {propext, Classical.choice, Quot.sound} for each theorem. A dash marks a definition (checked export, not a theorem axiom verdict). P = principal; S = supporting lemma; C = scientific corollary; F = field adapter; D = definition.

| Declaration | Group | Role | Axioms |
| --- | --- | --- | --- |
| p_plug_x_difference_identity | MONOTONICITY | S | A |
| p_plug_x_strict_antitone | MONOTONICITY | P | A |
| expected_null_or_one | NULL | P | A |
| binomialMass_nonneg | PROBABILITY | S | A |
| binomialMass_sum | PROBABILITY | P | A |
| fixed_boundary_quadratic | QUADRATIC | P | A |
| quadratic_at_one_eq_pi | QUADRATIC | C | A |
| QR_cast | ROOT-CERT | F | A |
| rootBracketCheck_iff | ROOT-CERT | S | A |
| rootBracketCheck_sound | ROOT-CERT | P | A |
| abs_sub_le_max_endpoint | ROOT-ERROR | S | A |
| candidateErrorBound | ROOT-ERROR | D | - |
| rootBracketCheck_candidate_error_sound | ROOT-ERROR | P | A |
| Q_at_one | ROOT-EXISTS | S | A |
| Q_at_zero | ROOT-EXISTS | S | A |
| Q_continuous | ROOT-EXISTS | S | A |
| Q_one_neg | ROOT-EXISTS | S | A |
| Q_zero_pos | ROOT-EXISTS | S | A |
| root_exists_in_unit_interval | ROOT-EXISTS | P | A |
| distinct_roots_product | ROOT-ORDER | S | A |
| root_in_unit_is_smaller | ROOT-ORDER | C | A |
| root_other_gt_one | ROOT-ORDER | P | A |
| leading_coeff_pos | ROOT-UNIQUE | S | A |
| root_unique_in_unit_interval | ROOT-UNIQUE | P | A |

### Registry and per-theorem axiom inventory

All names below have prefix CarfProofs.Projects.PS4LR. A = exactly {propext, Classical.choice, Quot.sound} for each theorem. A dash marks a definition (checked export, not a theorem axiom verdict). P = principal; S = supporting lemma; C = scientific corollary; F = field adapter; D = definition.

| Declaration | Group | Role | Axioms |
| --- | --- | --- | --- |
| betaBernstein_derivative | TAIL | S | A |
| betaBinomialLowerTail | TAIL | D | - |
| betaBinomialSize | TAIL | D | - |
| betaBinomialUpperTail | TAIL | D | - |
| betaBinomial_tails_sum | TAIL | S | A |
| betaDerivativeScale | TAIL | D | - |
| betaDerivativeScale_pos | TAIL | S | A |
| betaKernel | TAIL | D | - |
| betaTailPolynomial | TAIL | D | - |
| betaTailPolynomial_derivative | TAIL | S | A |
| betaTailPolynomial_eval | TAIL | S | A |
| betaTailPolynomial_one | TAIL | S | A |
| betaTailPolynomial_zero | TAIL | S | A |
| betaTail_hasDerivAt | TAIL | S | A |
| betaTail_integral | TAIL | S | A |
| betaTail_one | TAIL | S | A |
| beta_sum_difference | TAIL | S | A |
| incompleteBeta | TAIL | D | - |
| incompleteBeta_one_pos | TAIL | S | A |
| one_sub_regularizedIncompleteBeta_eq_lowerTail | TAIL | S | A |
| posterior_regularizedIncompleteBeta_tails | TAIL | S | A |
| regularizedIncompleteBeta | TAIL | D | - |
| regularizedIncompleteBeta_eq_upperTail | TAIL | P | A |

### Pinned environment and checking tools

Lean toolchain: leanprover/lean4:v4.29.0

Lean commit: 98dc76e3c0a9b856c9b98726b713fb04fab16740

Lake: 5.0.0-src+98dc76e

Mathlib: 8a178386ffc0f5fef0b77738bb5449d50efeea95

#### lean4export

Source revision: 5a53b634f6a3e21e55b4852337c4fcf0781ad1aa

Binary SHA256: dac79591dffbd075e1588eda0860a7e1f98206b7db00b14fbd101649f2f2c29d

#### comparator

Source revision: 2a00b30df5e9173e70c4e4ec669fdf03da3163b9

Binary SHA256: 0b137ddd60ebae23c72ec4eb67b2bd850c12ecc47c9b1d68c244ae16e2029c9d

Dependency lean4export: 048394e1afeeb52b0fa27bcf3f1ade2ff0f0ab6d

Dependency Lean4Checker: b7398199245524275543dec6113229c9bb4902e5

#### nanoda

Source revision: f67473ba5f9397266f89c7852082c9c914b5d219

Binary SHA256: 0636fe4db70f6034b2328cca21caf9318d81f261f9fee0fcd0e33e5103991fed

#### lean4lean / optional historical compatibility exercise

Upstream revision: 9e068dc21e6bebb8642e00c91305d03794355c46

Derived patch SHA256: 28b6f73905bd3d29e34ac80480027b2dc7b40aaff86ad27c6717adfe89ae8e08

Derived binary SHA256: 1d16fd3b393e99fb8fe0adbcfe0c3adfc2e307087440bc0355936478f3d2d85b

The separately recorded lean4lean derived fuel patch and failed compatibility attempt do not replace the mandatory checker set or imply full-project lean4lean acceptance.

### Source snapshots and evidence identity

#### Frozen paper baseline

95d7b0ea53b1557b40fd9aee74d0898b88611644

#### Executed F5 proof source

481c91369f498662da85080a7582b6070980ce3b

#### F6 closeout / formal source

64ef51474451fd72dc166a978bee43c5c97dc2d0

#### Private P0 delivered snapshot

58794c0653fc41e372dc152848fbe64b7239f358

#### P1 report authoring source

0c59319860a80ee85f8f808f5ba89e73561d1eb3

#### Standalone publication-source candidate

26d5bcc2cb63231a7ff2bd8ed65c2a24ff2c91fd

Private repository: CheyLoveday/ps4lr-refutation (PR #5). Standalone repository: CheyLoveday/ps4-lrcalc-endpoint-public; selected branch codex/p0-standalone-final, one parentless source commit. The public-source candidate remains private; P1 does not modify that tree. It does not yet contain this new report. P2 must bind the final report and public/package snapshot in the release manifest; no future commit is claimed here.

#### F6 evidence-manifest SHA256 (641 bindings)

535e606a91dfdf69268ace74aa08473b028861cff7f1d17866b842784a2281ce

#### P0 evidence-manifest SHA256 (30 bindings)

9a666d6b2675fbfb6dab31f9850afce32d8460d8eee48a6c45c2f01f4bc45e2b

#### P1 input-manifest SHA256

279e89695e909b8e4875c9d8d82118336b93df02f833700f12c48e74855c2808

### Artifact identity and handoff

#### Solution export / 209844784 bytes

1c5571ca0f095bb00fd1431c3eaf03da0fa1e8fc754e23567ac9cece830b1e6a

#### Frozen challenge export / 170817282 bytes

c2a940cae48b9f71bd45df29ae156a0dbb60fae5c48669ad6cccfc5d71103e69

#### Dependency cache manifest SHA256

7f0ec01c7516ec76a0c9e455bd1fa416105f451ede5c6126db4449922b4dbccd

37,413 compiled dependency files; 2,751,552,446 bytes. Exact dependency revisions are retained in lake-manifest.json and the F6 toolchain-provenance record. Project objects were not copied between the two F5 passes.

#### Original controlled-plan SHA256

500c921ad31b914e1e4efd5378908d4082b34f66b779fe6bfb2e045c90f3cc94

#### Evidence navigation

F6: formal-assurance-closeout.json, correspondence-review.md, axiom-audit.json, comparator-report.json, nanoda-report.json, lean4lean-report.json, clean-reproduction.json and toolchain-provenance.json under runs/formal-assurance-f6-20261018/small-retained-reports/. P0: p0-closeout.json, PUBLIC_SOURCE_MAP.json and PUBLIC_RELEASE_MANIFEST.json under runs/formal-assurance-p0-20261018/small-retained-reports/. Public readers have compact projections under formal/public-assurance/ in the standalone source snapshot.

P1 input-manifest.json binds report source, locks, evidence manifests, renderer version and installed font bytes. The output manifest separately binds the final PDF, extracted text, checks and visual-review record. It excludes itself. No PDF self-hash or future commit is embedded in the PDF.

#### Next gate: P2

Qualify the final standalone clone and three-PDF package: unchanged main paper, unchanged supplement, and this additive formal-assurance report. Create MEDRXIV_V1_MANIFEST.json only with the final package identities. Author approval/release locking (P3) and posting/public visibility (P4) remain pending. No merge, release tag or approval is inferred from P1 completion.
